# Prescribing of medicines with pharmacogenetic guidance among 16 million adults in English primary care: a population-based cohort study

**DOI:** 10.64898/2026.12.15.26369921

**Authors:** Cynthia Wright Drakesmith, Innocent Erone, Rik van der Veen, Michael McKenna, Margaret Smith, Clare Bankhead, Hayley Wickens, Videha Sharma, John H. McDermott, Katherine Payne, William G. Newman, Tony Thornburn, Padraig Dixon

**Affiliations:** Nuffield Department of Primary Care Health Sciences, University of Oxford, Oxford, UK; University Hospital Southampton NHS Foundation Trust and Central and South Genomic Medicine Service Alliance, Southampton, UK; Manchester Centre for Genomic Medicine, Manchester University NHS Foundation Trust and Division of Evolution, Infection and Genomics, The University of Manchester, Manchester, UK; Manchester Centre for Health Economics, The University of Manchester, Manchester, UK; Patient and Public Involvement Representative, Central and South Genomic Medicine Service Alliance, UK

**Keywords:** pharmacogenetics, prescribing, primary care, polypharmacy, health inequalities, electronic health records

## Abstract

**Aim:** To describe the extent and distribution of prescribing of medicines with actionable pharmacogenetic guidance in English primary care and compare strategies for targeting pharmacogenetic testing.

**Methods:** Retrospective population-based cohort study of adults registered with English general practices in the Clinical Practice Research Datalink Aurum database between 2006 and 2024. Medicines were included where drug–gene pairs carried actionable guidance for CYP2C19, CYP2D6, CYP2C9 or SLCO1B1. The primary outcome was receipt of at least one such medicine in each patient’s most recent year of follow-up. We used sex-stratified multivariable logistic regression to examine associated patient characteristics, compared eight strategies for targeting testing, and applied ancestry-specific phenotype frequencies to estimate prescribing potentially informed by genotype.

**Results:** Of 16,131,235 eligible adults, 38.0% received a medicine with actionable pharmacogenetic guidance in their most recent year of follow-up, accounting for 95.4 million prescriptions. Prescribing increased with age, with adjusted odds peaking at 75 -84 years compared with 18 -39 years (women: odds ratio 5.97, 95% CI 5.93 -6.02; men: 7.38, 95% CI 7.31 -7.44). Among treated patients aged 75 -84 years, 63% received medicines relevant to two or more pharmacogenes. Selecting adults receiving three or more medicines (34.7% of the cohort) would cover 90.7% of prescribing with pharmacogenetic guidance, outperforming age-based strategies. Across the entire study period, 60.6% received at least one such medicine, accounting for 706 million prescriptions, of which an estimated 350.5 million could have had drug choice or dosing informed by genotype. Prescribing was generally less common in minority ethnic groups, including after adjustment.

**Conclusion:** Medicines with actionable pharmacogenetic guidance are widely prescribed in English primary care, with multiple pharmacogenes frequently relevant to older patients, supporting panel-based testing. Targeting testing by existing medication burden could capture most relevant prescribing while testing approximately one-third of adults, more efficiently than age-based selection. However, these estimates reflect observed prescribing rather than prospective clinical benefit, and implementation must consider the potential to exacerbate ethnic inequalities in healthcare.

**What is already known about this subject:**

- Medicines with actionable pharmacogenetic guidance are commonly prescribed in UK primary care, more so with age and multimorbidity.
- Pharmacogenetic-guided prescribing is not routine in the NHS, although national policy has committed to it.
- Who should be tested, and for which genes, is unclear.

**What this study adds:**

- In their most recent year of follow-up, 38% of 16 million English adults received a medicine with actionable pharmacogenetic guidance (95.4 million prescriptions). Across the 18-year study period, 61% received such medicines (706 million prescriptions), of which approximately half (350.5 million) could potentially have had prescribing informed by genotype.
- Targeting adults receiving three or more medicines (35% of the population) would cover 91% of relevant prescribing, outperforming age-based strategies. Pharmacogenetic prescribing frequently involved multiple genes, supporting panel testing.
- Ethnic differences in pharmacogenetic prescribing persisted after adjustment, highlighting the need to ensure targeted testing strategies do not exacerbate existing healthcare inequalities.

## Introduction

Medicines are the most widely used therapeutic intervention in healthcare: 1.26 billion prescription items were dispensed in primary care in England in 2024/25.[1] Individuals vary considerably in treatment effectiveness, tolerability and risk of adverse reactions, particularly among patients with multimorbidity and polypharmacy.[2] Inherited variation in drug transport and metabolism is an important contributor to this variability, and pharmacogenetics uses it to optimise medicine selection and dosing.[3]

International consortia, including the Clinical Pharmacogenetics Implementation Consortium (CPIC), have issued prescribing recommendations for clinically actionable drug–gene pairs involving antidepressants, opioids, proton pump inhibitors, statins, antiplatelet agents and anticoagulants.[4,5] Almost all individuals carry at least one actionable pharmacogenetic variant,[6] and genotype-guided prescribing using a 12-gene panel reduced clinically relevant adverse drug reactions in a multicenter implementation trial.[7]

Pharmacogenetic-guided prescribing is not yet routine in most National Health Service (NHS) settings.[8] Existing studies show that prescribing of medicines with pharmacogenetic guidance is common in primary care and rises with age and multimorbidity.[9] Large-scale evidence on how such prescribing is distributed, and on which patients may benefit from testing, is needed to inform implementation.

The 2025 10 Year Health Plan for England commits to mainstreaming pharmacogenomics in medicines optimisation and adding pharmacogenomic profiling to the NHS Health Check.[10] Initiatives are already testing how to deliver results and decision support into prescribing pathways.[11,12]

We used the Clinical Practice Research Datalink (CPRD) Aurum database to describe the scale and distribution of pharmacogenetic prescribing in English primary care, identify the patient characteristics associated with it, compare strategies for targeting pharmacogenetic testing, and estimate the prescribing that genotype could have informed.

## Methods

### Study design and data source

We conducted a retrospective population-based cohort study using CPRD Aurum, which holds anonymised electronic health records from English general practices using EMIS Web and is broadly representative of the English population.[13] Records were linked to ethnicity and to Index of Multiple Deprivation (IMD) data.

### Study population and period

Males and females aged 18 years and over with at least two years of continuous registration with a CPRD Aurum practice between 1 June 2006 and 31 May 2024 who were eligible for CPRD linkage to Hospital Episode Statistics (HES), IMD, Office for National Statistics (ONS) and ethnicity data were included. Supplementary Figure S1 shows the derivation of the study population.

### Pharmacogenetic medicines

Medicines were classified as pharmacogenetic where the drug–gene pair carried an actionable recommendation in the ClinPGx clinical guideline annotations.[4,5] Analyses covered four pharmacogenes: *CYP2C19, CYP2D6, CYP2C9* and *SLCO1B1*, which previously have been shown to encompass the majority of medicines with pharmacogenetic guidance prescribed in primary care [9]. Locally acting formulations were excluded. Medicines carrying guidance for more than one gene were counted under each, so gene-specific totals exceed unique prescriptions. The full medicine list is provided on the <u>project GitHub repository (</u>https://github.com/ndpchs-cprd/25_005145/blob/main/Codelists/Medication_List).

### Patient characteristics

Characteristics comprised age at index date, sex, ethnicity, IMD quintile, ONS region, long-term conditions and polypharmacy. Twenty-two prevalent long-term conditions were ascertained prior to the final year of follow up (listed in Figure 3). Code lists for each condition were independently validated by two clinicians or pharmacists and are available on the project GitHub repository. Multimorbidity was defined as two or more long-term conditions. Polypharmacy was categorised by the number of other medicines prescribed four months before the index date, counting medicines covering >95% of prescriptions in the CPRD Aurum database (drug code list on the project GitHub repository).

### Data cleaning

Eligible patients had acceptable data quality, at least two years of continuous follow-up, and linkage to HES, ONS and IMD records. Records with impossible dates or implausible ages were excluded. Medical and product code lists identified prevalent long-term conditions, pharmacogenetic prescriptions and defined polypharmacy.

### Index date and outcome definition

Each patient was assigned an index date one year before the end of observation, defined as the earliest of deregistration, death or study end, in order to capture the most recent prescribing activity for analysis. The primary outcome was receipt of at least one pharmacogenetic medicine in the following year. Secondary outcome measures were the number of pharmacogenetic prescriptions, the number of distinct pharmacogenetic medicines, and the number of the four pharmacogenes implicated. Prescribing across the whole study period, including trends in prescribing, is reported separately. We also studied as outcomes the estimation of genotype-informed prescribing, and targeting strategies, which are described in turn below.

### Further outcomes: genotype-informed prescribing

Ancestry-specific phenotype frequencies were taken from CPIC biogeographical population tables, which group populations using the standardised biogeographic system adopted for pharmacogenetic allele frequency reporting.[14] Analyses were restricted to the CPRD White, Asian and Black groups, mapped to the CPIC European, Central/South Asian and East Asian, and Sub-Saharan African and African American/Afro-Caribbean groups respectively. Mixed, Other and Unknown were excluded as no corresponding CPIC frequencies exist. The CPIC American group was not used, being demographically heterogeneous and not a reasonable proxy for a UK White population. Sub-groups were weighted using 2021 Census distributions for England and Wales[15]: for the Black group, Black African (70.5%) to Sub-Saharan African and Black Caribbean (29.5%) to African American/Afro-Caribbean; for the Asian group, Indian, Pakistani and Bangladeshi (74% of the Asian group) to Central/South Asian and Chinese and Other Asian (26%) to East Asian, the Other Asian category being heterogeneous and this assignment a simplification. For each gene the proportion of non-normal phenotypes was calculated as one minus the normal and indeterminate proportions, where normal denotes the Normal Metabolizer or Normal Function phenotype for CYP2C19 and SLCO1B1, activity score 2.0 for CYP2C9, and activity scores 1.25 to 2.25 for CYP2D6. These proportions were applied to observed prescribing counts (Supplementary Figure S5). The estimates are a theoretical upper bound and should not be read as evidence of inappropriate prescribing. Confidence intervals were not calculated, as the estimates are deterministic projections from observed counts and externally derived frequencies.

### Further outcomes: targeting strategies

To evaluate pharmacogenetic testing strategies that may be considered given the scale and pattern of prescribing, we specified eight pharmacogenetic testing strategies. They were: universal testing; age 40, 65 and 75 years and over; one or more and two or more long-term conditions; three or more medicines (PGx or other) and two combinations of age and morbidity. For each strategy, we calculated the share of the cohort tested (patients included in each testing strategy ÷ entire cohort (16,131,235)), the share of prescribing in the most recent year that a test would have covered (prescriptions issued to selected patients ÷ (all pharmacogenetic prescriptions in the last year of follow up (95.4 million)), and the share of patients issued a pharmacogenetic prescription it would have included (patients included in each testing strategy receiving at least one such prescription ÷ number of patients who received a pharmacogenetic prescription in the most recent year of follow up (6,129,008)), counting a prescription as ‘covered’ where its recipient was included by the strategy. The percent of prescriptions captured by each strategy was plotted against the population share.

### Statistical analyses

Descriptive statistics are presented as frequencies and percentages with 95% confidence intervals (CI). Multivariable logistic regression examined associations between sex-stratified patient characteristics and issue of a pharmacogenetic medicine in the most recent year of follow-up. Covariates were age group, ethnicity, IMD quintile, region and recorded long-term conditions.

Multimorbidity and polypharmacy were excluded as covariates to avoid introducing collinearity and partial circularity, respectively. Results are presented as adjusted odds ratios (OR) with 95% CI. Standard errors were not adjusted for clustering within practices, so confidence intervals are likely narrower than the true precision. Data management was carried out in SQL. Statistical analyses were conducted in Python (version 3.13.5) using the statsmodels (version 0.14.4) and pandas (version 2.2.3) packages.

### Ethics and approvals

The CPRD electronic Research Applications Portal (eRAP) approved the pre-specified protocol (25_005145). CPRD has ethics approval from the Health Research Authority to support research using anonymised patient data, under which this study was deemed exempt from obtaining informed consent (National Research Ethics Service Committee ethics approval 21/EM/0265).

## Results

### Cohort and patients prescribed pharmacogenetic medicines

Of 49.6 million patients in CPRD Aurum, 16,131,235 adults met the eligibility criteria. In their most recent year of follow-up, 6,129,008 of these (38.0%) were prescribed a medicine with pharmacogenetic prescribing guidance, accounting for 95.4 million prescriptions. Across the whole study period, 9,774,228 (60.6%) received at least one such medicine, totaling 706 million prescriptions.

The primary outcome of prescribing of pharmacogenetic medicines rose steeply with age, from 15.4% at 18 to 39-years to a peak of 80.0% at 75 to 84-years, falling slightly thereafter (Table 1). Women were more likely than men to be prescribed a medicine with pharmacogenetic guidance overall (40.7% vs 35.2%), but this concealed a crossover: the female excess was confined to adults under 65 and reversed beyond it, men exceeding women by 2 to 3 percentage points in every older band.

**Table 1.** Demographic characteristics of the cohort and the unadjusted proportion prescribed a pharmacogenetic medicine in the most recent year of follow-up.

| **Variable** | **Category** | **Population N (%)** | **Outcome N (%) [95% CI]** | **Female N (%)** | **Female Outcome %** | **Male N (%)** | **Male Outcome %** |
|---|---|---|---|---|---|---|---|
| **Total population** |  | **16,131,235 (100.0)** | **6,129,008 (38.0) [38.0 - 38.0]** |  |  |  |  |
| **Sex** | Female | 8,172,967 (50.7) | 3,327,131 (40.7) [40.7 - 40.7] |  |  |  |  |
|  | Male | 7,958,268 (49.3) | 2,801,877 (35.2) [35.2 - 35.2] |  |  |  |  |
| **Age** | 18-39 | 6,531,836 (40.5) | 1,008,403 (15.4) [15.4 - 15.5] | 3,321,863 (40.6) | 19.1 | 3,209,973 (40.3) | 11.7 |
|  | 40-64 | 5,710,376 (35.4) | 2,209,055 (38.7) [38.6 - 38.7] | 2,749,125 (33.6) | 41.4 | 2,961,251 (37.2) | 36.1 |
|  | 65-74 | 1,647,809 (10.2) | 1,140,568 (69.2) [69.1 - 69.3] | 820,435 (10.0) | 67.8 | 827,374 (10.4) | 70.6 |
|  | 75-84 | 1,370,983 (8.5) | 1,096,347 (80.0) [79.9 - 80.0] | 728,958 (8.9) | 79.0 | 642,025 (8.1) | 81.1 |
|  | 85+ | 870,231 (5.4) | 674,635 (77.5) [77.4 - 77.6] | 552,586 (6.8) | 76.5 | 317,645 (4.0) | 79.3 |
| **Ethnicity** | Asian | 1,350,204 (8.4) | 387,336 (28.7) [28.6 - 28.8] | 681,291 (8.3) | 29.3 | 668,913 (8.4) | 28.1 |
|  | Black | 720,760 (4.5) | 198,235 (27.5) [27.4 - 27.6] | 367,082 (4.5) | 30.6 | 353,678 (4.4) | 24.3 |
|  | Mixed | 243,666 (1.5) | 55,657 (22.8) [22.7 - 23.0] | 126,462 (1.5) | 25.4 | 117,204 (1.5) | 20.0 |
|  | Other | 95,349 (0.6) | 11,685 (12.3) [12.0 - 12.5] | 40,899 (0.5) | 13.4 | 54,450 (0.7) | 11.4 |
|  | Unknown | 639,656 (4.0) | 88,797 (13.9) [13.8 - 14.0] | 233,067 (2.9) | 18.2 | 406,589 (5.1) | 11.4 |
|  | White | 13,081,600 (81.1) | 5,387,298 (41.2) [41.2 - 41.2] | 6,724,166 (82.3) | 43.7 | 6,357,434 (79.9) | 38.6 |
| **Region** | East of England | 675,466 (4.2) | 267,312 (39.6) [39.5 - 39.7] | 344,761 (4.2) | 41.9 | 330,705 (4.2) | 37.1 |
|  | East Midlands | 438,379 (2.7) | 146,805 (33.5) [33.3 - 33.6] | 219,913 (2.7) | 36.6 | 218,466 (2.7) | 30.4 |
|  | West Midlands | 2,473,399 (15.3) | 1,063,009 (43.0) [42.9 - 43.0] | 1,247,056 (15.3) | 46.2 | 1,226,343 (15.4) | 39.7 |
|  | London | 3,470,627 (21.5) | 977,895 (28.2) [28.1 - 28.2] | 1,765,130 (21.6) | 30.1 | 1,705,497 (21.4) | 26.2 |
|  | North East | 500,552 (3.1) | 228,296 (45.6) [45.5 - 45.7] | 253,202 (3.1) | 49.0 | 247,350 (3.1) | 42.2 |
|  | North West | 2,797,457 (17.3) | 1,212,812 (43.4) [43.3 - 43.4] | 1,409,734 (17.2) | 46.4 | 1,387,723 (17.4) | 40.3 |
|  | Yorkshire and Humber | 602,481 (3.7) | 231,455 (38.4) [38.3 - 38.5] | 302,525 (3.7) | 41.7 | 299,956 (3.8) | 35.1 |
|  | South East | 3,228,528 (20.0) | 1,230,162 (38.1) [38.0 - 38.2] | 1,645,511 (20.1) | 40.9 | 1,583,017 (19.9) | 35.2 |
|  | South West | 1,944,346 (12.1) | 771,262 (39.7) [39.6 - 39.7] | 985,135 (12.1) | 42.5 | 959,211 (12.1) | 36.7 |
| **IMD quintile** | Quintile 1 | 3,138,746 (19.5) | 1,193,373 (38.0) [38.0 - 38.1] | 1,605,503 (19.6) | 39.9 | 1,533,243 (19.3) | 36.1 |
|  | Quintile 2 | 3,262,310 (20.2) | 1,238,233 (38.0) [37.9 - 38.0] | 1,662,610 (20.3) | 40.1 | 1,599,700 (20.1) | 35.7 |
|  | Quintile 3 | 3,217,259 (19.9) | 1,186,896 (36.9) [36.8 - 36.9] | 1,639,296 (20.1) | 39.3 | 1,577,963 (19.8) | 34.4 |
|  | Quintile 4 | 3,441,878 (21.3) | 1,242,189 (36.1) [36.0 - 36.1] | 1,736,729 (21.2) | 39.1 | 1,705,149 (21.4) | 33.0 |
|  | Quintile 5 | 3,071,042 (19.0) | 1,268,317 (41.3) [41.2 - 41.4] | 1,528,829 (18.7) | 45.6 | 1,542,213 (19.4) | 37.1 |
| Variable | Category | Population, n (%) | Prescribed, n (%) [95% CI] | Women, n (%) | Women prescribed, % | Men, n (%) | Men prescribed, % |
| Total population |  | 16,131,235 (100.0) | 6,129,008 (38.0) [38.0–38.0] |  |  |  |  |
| Sex | Female | 8,172,967 (50.7) | 3,327,131 (40.7) [40.7–40.7] |  |  |  |  |
|  | Male | 7,958,268 (49.3) | 2,801,877 (35.2) [35.2–35.2] |  |  |  |  |
| Age, years | 18–39 | 6,531,836 (40.5) | 1,008,403 (15.4) [15.4–15.5] | 3,321,863 (40.6) | 19.1 | 3,209,973 (40.3) | 11.7 |
|  | 40–64 | 5,710,376 (35.4) | 2,209,055 (38.7) [38.6–38.7] | 2,749,125 (33.6) | 41.4 | 2,961,251 (37.2) | 36.1 |
|  | 65–74 | 1,647,809 (10.2) | 1,140,568 (69.2) [69.1–69.3] | 820,435 (10.0) | 67.8 | 827,374 (10.4) | 70.6 |
|  | 75–84 | 1,370,983 (8.5) | 1,096,347 (80.0) [79.9–80.0] | 728,958 (8.9) | 79.0 | 642,025 (8.1) | 81.1 |
|  | 85+ | 870,231 (5.4) | 674,635 (77.5) [77.4–77.6] | 552,586 (6.8) | 76.5 | 317,645 (4.0) | 79.3 |
| Ethnicity | Asian | 1,350,204 (8.4) | 387,336 (28.7) [28.6–28.8] | 681,291 (8.3) | 29.3 | 668,913 (8.4) | 28.1 |
|  | Black | 720,760 (4.5) | 198,235 (27.5) [27.4–27.6] | 367,082 (4.5) | 30.6 | 353,678 (4.4) | 24.3 |
|  | Mixed | 243,666 (1.5) | 55,657 (22.8) [22.7–23.0] | 126,462 (1.5) | 25.4 | 117,204 (1.5) | 20.0 |
|  | Other | 95,349 (0.6) | 11,685 (12.3) [12.0–12.5] | 40,899 (0.5) | 13.4 | 54,450 (0.7) | 11.4 |
|  | Unknown | 639,656 (4.0) | 88,797 (13.9) [13.8–14.0] | 233,067 (2.9) | 18.2 | 406,589 (5.1) | 11.4 |
|  | White | 13,081,600 (81.1) | 5,387,298 (41.2) [41.2–41.2] | 6,724,166 (82.3) | 43.7 | 6,357,434 (79.9) | 38.6 |
| Region | East of England | 675,466 (4.2) | 267,312 (39.6) [39.5–39.7] | 344,761 (4.2) | 41.9 | 330,705 (4.2) | 37.1 |
|  | East Midlands | 438,379 (2.7) | 146,805 (33.5) [33.3–33.6] | 219,913 (2.7) | 36.6 | 218,466 (2.7) | 30.4 |
|  | West Midlands | 2,473,399 (15.3) | 1,063,009 (43.0) [42.9–43.0] | 1,247,056 (15.3) | 46.2 | 1,226,343 (15.4) | 39.7 |
|  | London | 3,470,627 (21.5) | 977,895 (28.2) [28.1–28.2] | 1,765,130 (21.6) | 30.1 | 1,705,497 (21.4) | 26.2 |
|  | North East | 500,552 (3.1) | 228,296 (45.6) [45.5–45.7] | 253,202 (3.1) | 49.0 | 247,350 (3.1) | 42.2 |
|  | North West | 2,797,457 (17.3) | 1,212,812 (43.4) [43.3–43.4] | 1,409,734 (17.2) | 46.4 | 1,387,723 (17.4) | 40.3 |
|  | Yorkshire and Humber | 602,481 (3.7) | 231,455 (38.4) [38.3–38.5] | 302,525 (3.7) | 41.7 | 299,956 (3.8) | 35.1 |
|  | South East | 3,228,528 (20.0) | 1,230,162 (38.1) [38.0–38.2] | 1,645,511 (20.1) | 40.9 | 1,583,017 (19.9) | 35.2 |
|  | South West | 1,944,346 (12.1) | 771,262 (39.7) [39.6–39.7] | 985,135 (12.1) | 42.5 | 959,211 (12.1) | 36.7 |
| IMD quintile | 1 (least deprived) | 3,138,746 (19.5) | 1,193,373 (38.0) [38.0–38.1] | 1,605,503 (19.6) | 39.9 | 1,533,243 (19.3) | 36.1 |
|  | 2 | 3,262,310 (20.2) | 1,238,233 (38.0) [37.9–38.0] | 1,662,610 (20.3) | 40.1 | 1,599,700 (20.1) | 35.7 |
|  | 3 | 3,217,259 (19.9) | 1,186,896 (36.9) [36.8–36.9] | 1,639,296 (20.1) | 39.3 | 1,577,963 (19.8) | 34.4 |
|  | 4 | 3,441,878 (21.3) | 1,242,189 (36.1) [36.0–36.1] | 1,736,729 (21.2) | 39.1 | 1,705,149 (21.4) | 33.0 |
|  | 5 (most deprived) | 3,071,042 (19.0) | 1,268,317 (41.3) [41.2–41.4] | 1,528,829 (18.7) | 45.6 | 1,542,213 (19.4) | 37.1 |

CI, confidence interval; IMD, Index of Multiple Deprivation. Prescribed = received at least one pharmacogenetic medicine in the most recent year of follow-up.

By ethnicity, unadjusted proportions of prescribing were highest in White patients (41.2%), followed by Asian (28.7%), Black (27.5%) and Mixed (22.8%), and lowest where ethnicity was Other (12.3%) or unrecorded (13.9%). Deprivation showed a different pattern, prescribing declining from 38.0% in the least deprived quintile to 36.1% in quintile 4 before rising to 41.3% in the most deprived. Almost all of this deprivation-related prescribing was in women: prescribing rose from 39.9% to 45.6% across quintiles 1 to 5, against 36.1% to 37.1% in men. Regional variation ranged from 28.2% in London to 45.6% in the North East.

Prescribing tracked clinical burden (Table 2), rising from 20.1% among patients with no or one long-term condition to 88.8% with four or more, and from 8.2% among those on no other medication to 89.8% on six or more. Within every stratum of polypharmacy above zero, men were more likely than women to be prescribed a medicine with pharmacogenetic guidance (Table 2). The higher overall proportion in women therefore reflects their greater likelihood of being prescribed any kind of medication (62.0% vs 45.7%); among patients already receiving medicines, men were the more likely to receive one with pharmacogenetic guidance.

**Table 2.** Clinical characteristics of the cohort and the unadjusted proportion prescribed a pharmacogenetic medicine in the most recent year of follow-up.

| **Variable** | **Category** | **Population N (%)** | **Outcome N (%) [95% CI]** | **Female N (%)** | **Female Outcome %** | **Male N (%)** | **Male Outcome %** |
|---|---|---|---|---|---|---|---|
| **Total population** |  | **16,131,235 (100.0)** | **6,129,008 (38.0) [38.0 - 38.0]** |  |  |  |  |
| **Multimorbidity** | 0-1 | 10,362,571 (64.2) | 2,079,711 (20.1) [20.0 - 20.1] | 4,934,202 (60.4) | 21.7 | 5,428,369 (68.2) | 18.6 |
|  | 2-3 | 3,962,689 (24.6) | 2,445,111 (61.7) [61.7 - 61.8] | 2,224,776 (27.2) | 61.5 | 1,737,913 (21.8) | 62.0 |
|  | 4+ | 1,805,975 (11.2) | 1,604,186 (88.8) [88.8 - 88.9] | 1,013,989 (12.4) | 87.6 | 791,986 (10.0) | 90.3 |
| **Polypharmacy** | 0 | 7,422,745 (46.0) | 611,090 (8.2) [8.2 - 8.3] | 3,104,516 (38.0) | 9.2 | 4,318,229 (54.3) | 7.5 |
|  | 1-2 | 3,108,659 (19.3) | 1,110,143 (35.7) [35.7 - 35.8] | 1,889,604 (23.1) | 32.5 | 1,219,055 (15.3) | 40.7 |
|  | 3-5 | 2,384,251 (14.8) | 1,520,052 (63.8) [63.7 - 63.8] | 1,368,004 (16.7) | 60.3 | 1,016,247 (12.8) | 68.5 |
|  | 6+ | 3,215,580 (19.9) | 2,887,723 (89.8) [89.8 - 89.8] | 1,810,843 (22.2) | 88.5 | 1,404,737 (17.7) | 91.5 |
| **Long-term conditions** | Anxiety | 3,014,425 (18.7) | 1,729,523 (57.4) [57.3 - 57.4] | 1,887,086 (23.1) | 59.6 | 1,127,339 (14.2) | 53.7 |
|  | Asthma | 2,614,656 (16.2) | 1,182,509 (45.2) [45.2 - 45.3] | 1,372,250 (16.8) | 51.1 | 1,242,406 (15.6) | 38.7 |
|  | Atrial fibrillation | 619,041 (3.8) | 528,265 (85.3) [85.2 - 85.4] | 277,882 (3.4) | 85.5 | 341,159 (4.3) | 85.2 |
|  | Blindness | 185,681 (1.2) | 136,340 (73.4) [73.2 - 73.6] | 104,106 (1.3) | 75.2 | 81,575 (1.0) | 71.2 |
|  | Cancer | 951,231 (5.9) | 708,668 (74.5) [74.4 - 74.6] | 505,756 (6.2) | 72.9 | 445,475 (5.6) | 76.3 |
|  | CHD | 928,946 (5.8) | 855,023 (92.0) [92.0 - 92.1] | 362,546 (4.4) | 91.2 | 566,400 (7.1) | 92.6 |
|  | CKD 3-5 | 976,644 (6.1) | 838,761 (85.9) [85.8 - 86.0] | 562,894 (6.9) | 85.0 | 413,750 (5.2) | 87.1 |
|  | COPD | 629,794 (3.9) | 512,672 (81.4) [81.3 - 81.5] | 303,156 (3.7) | 82.2 | 326,638 (4.1) | 80.7 |
|  | Dementia | 333,345 (2.1) | 259,888 (78.0) [77.8 - 78.1] | 212,714 (2.6) | 76.0 | 120,631 (1.5) | 81.4 |
|  | Depression | 3,967,165 (24.6) | 2,316,937 (58.4) [58.4 - 58.5] | 2,468,508 (30.2) | 60.5 | 1,498,657 (18.8) | 54.9 |
|  | Type 2 diabetes | 1,192,933 (7.4) | 1,041,625 (87.3) [87.3 - 87.4] | 532,055 (6.5) | 87.5 | 660,878 (8.3) | 87.2 |
|  | Hearing loss | 802,616 (5.0) | 543,641 (67.7) [67.6 - 67.8] | 402,117 (4.9) | 68.8 | 400,499 (5.0) | 66.7 |
|  | Heart failure | 483,902 (3.0) | 421,205 (87.0) [86.9 - 87.1] | 215,786 (2.6) | 86.3 | 268,116 (3.4) | 87.7 |
|  | Hypertension | 3,195,701 (19.8) | 2,461,688 (77.0) [77.0 - 77.1] | 1,663,585 (20.4) | 76.5 | 1,532,116 (19.3) | 77.6 |
|  | Intellectual disability | 136,957 (0.8) | 64,017 (46.7) [46.5 - 47.0] | 53,344 (0.7) | 52.7 | 83,613 (1.1) | 43.0 |
|  | Limited mobility | 747,735 (4.6) | 617,547 (82.6) [82.5 - 82.7] | 455,121 (5.6) | 82.3 | 292,614 (3.7) | 83.0 |
|  | Osteoporosis | 537,073 (3.3) | 409,698 (76.3) [76.2 - 76.4] | 455,014 (5.6) | 75.4 | 82,059 (1.0) | 81.1 |
|  | Parkinson's | 69,872 (0.4) | 54,577 (78.1) [77.8 - 78.4] | 29,028 (0.4) | 78.2 | 40,844 (0.5) | 78.0 |
|  | PVD/PAD | 224,891 (1.4) | 198,320 (88.2) [88.1 - 88.3] | 93,977 (1.1) | 84.8 | 130,914 (1.6) | 90.6 |
|  | Rheumatoid arthritis | 303,281 (1.9) | 244,863 (80.7) [80.6 - 80.9] | 205,609 (2.5) | 80.6 | 97,672 (1.2) | 81.0 |
|  | Schizophrenia | 81,371 (0.5) | 49,727 (61.1) [60.8 - 61.4] | 31,064 (0.4) | 67.1 | 50,307 (0.6) | 57.4 |
|  | Stroke | 516,865 (3.2) | 470,409 (91.0) [90.9 - 91.1] | 252,993 (3.1) | 90.4 | 263,872 (3.3) | 91.6 |
| Variable | Category | Population, n (%) | Prescribed, n (%) [95% CI] | Women, n (%) | Women prescribed, % | Men, n (%) | Men prescribed, % |
| Total population |  | 16,131,235 (100.0) | 6,129,008 (38.0) [38.0–38.0] |  |  |  |  |
| Long-term conditions, number | 0–1 | 10,362,571 (64.2) | 2,079,711 (20.1) [20.0–20.1] | 4,934,202 (60.4) | 21.7 | 5,428,369 (68.2) | 18.6 |
|  | 2–3 | 3,962,689 (24.6) | 2,445,111 (61.7) [61.7–61.8] | 2,224,776 (27.2) | 61.5 | 1,737,913 (21.8) | 62.0 |
|  | 4+ | 1,805,975 (11.2) | 1,604,186 (88.8) [88.8–88.9] | 1,013,989 (12.4) | 87.6 | 791,986 (10.0) | 90.3 |
| Other medicines, number | 0 | 7,422,745 (46.0) | 611,090 (8.2) [8.2–8.3] | 3,104,516 (38.0) | 9.2 | 4,318,229 (54.3) | 7.5 |
|  | 1–2 | 3,108,659 (19.3) | 1,110,143 (35.7) [35.7–35.8] | 1,889,604 (23.1) | 32.5 | 1,219,055 (15.3) | 40.7 |
|  | 3–5 | 2,384,251 (14.8) | 1,520,052 (63.8) [63.7–63.8] | 1,368,004 (16.7) | 60.3 | 1,016,247 (12.8) | 68.5 |
|  | 6+ | 3,215,580 (19.9) | 2,887,723 (89.8) [89.8–89.8] | 1,810,843 (22.2) | 88.5 | 1,404,737 (17.7) | 91.5 |
| Long-term condition | Anxiety | 3,014,425 (18.7) | 1,729,523 (57.4) [57.3–57.4] | 1,887,086 (23.1) | 59.6 | 1,127,339 (14.2) | 53.7 |
|  | Asthma | 2,614,656 (16.2) | 1,182,509 (45.2) [45.2–45.3] | 1,372,250 (16.8) | 51.1 | 1,242,406 (15.6) | 38.7 |
|  | Atrial fibrillation | 619,041 (3.8) | 528,265 (85.3) [85.2–85.4] | 277,882 (3.4) | 85.5 | 341,159 (4.3) | 85.2 |
|  | Blindness | 185,681 (1.2) | 136,340 (73.4) [73.2–73.6] | 104,106 (1.3) | 75.2 | 81,575 (1.0) | 71.2 |
|  | Cancer | 951,231 (5.9) | 708,668 (74.5) [74.4–74.6] | 505,756 (6.2) | 72.9 | 445,475 (5.6) | 76.3 |
|  | Coronary heart disease | 928,946 (5.8) | 855,023 (92.0) [92.0–92.1] | 362,546 (4.4) | 91.2 | 566,400 (7.1) | 92.6 |
|  | Chronic kidney disease, stages 3–5 | 976,644 (6.1) | 838,761 (85.9) [85.8–86.0] | 562,894 (6.9) | 85.0 | 413,750 (5.2) | 87.1 |
|  | Chronic obstructive pulmonary disease | 629,794 (3.9) | 512,672 (81.4) [81.3–81.5] | 303,156 (3.7) | 82.2 | 326,638 (4.1) | 80.7 |
|  | Dementia | 333,345 (2.1) | 259,888 (78.0) [77.8–78.1] | 212,714 (2.6) | 76.0 | 120,631 (1.5) | 81.4 |
|  | Depression | 3,967,165 (24.6) | 2,316,937 (58.4) [58.4–58.5] | 2,468,508 (30.2) | 60.5 | 1,498,657 (18.8) | 54.9 |
|  | Type 2 diabetes | 1,192,933 (7.4) | 1,041,625 (87.3) [87.3–87.4] | 532,055 (6.5) | 87.5 | 660,878 (8.3) | 87.2 |
|  | Hearing loss | 802,616 (5.0) | 543,641 (67.7) [67.6–67.8] | 402,117 (4.9) | 68.8 | 400,499 (5.0) | 66.7 |
|  | Heart failure | 483,902 (3.0) | 421,205 (87.0) [86.9–87.1] | 215,786 (2.6) | 86.3 | 268,116 (3.4) | 87.7 |
|  | Hypertension | 3,195,701 (19.8) | 2,461,688 (77.0) [77.0–77.1] | 1,663,585 (20.4) | 76.5 | 1,532,116 (19.3) | 77.6 |
|  | Intellectual disability | 136,957 (0.8) | 64,017 (46.7) [46.5–47.0] | 53,344 (0.7) | 52.7 | 83,613 (1.1) | 43.0 |
|  | Limited mobility | 747,735 (4.6) | 617,547 (82.6) [82.5–82.7] | 455,121 (5.6) | 82.3 | 292,614 (3.7) | 83.0 |
|  | Osteoporosis | 537,073 (3.3) | 409,698 (76.3) [76.2–76.4] | 455,014 (5.6) | 75.4 | 82,059 (1.0) | 81.1 |
|  | Parkinson's disease | 69,872 (0.4) | 54,577 (78.1) [77.8–78.4] | 29,028 (0.4) | 78.2 | 40,844 (0.5) | 78.0 |
|  | Peripheral vascular disease | 224,891 (1.4) | 198,320 (88.2) [88.1–88.3] | 93,977 (1.1) | 84.8 | 130,914 (1.6) | 90.6 |
|  | Rheumatoid arthritis | 303,281 (1.9) | 244,863 (80.7) [80.6–80.9] | 205,609 (2.5) | 80.6 | 97,672 (1.2) | 81.0 |
|  | Schizophrenia | 81,371 (0.5) | 49,727 (61.1) [60.8–61.4] | 31,064 (0.4) | 67.1 | 50,307 (0.6) | 57.4 |
|  | Stroke | 516,865 (3.2) | 470,409 (91.0) [90.9–91.1] | 252,993 (3.1) | 90.4 | 263,872 (3.3) | 91.6 |

CI, confidence interval. Other medicines = medicines other than pharmacogenetic medicines prescribed in the four months before the index date.

Prescribing exceeded 85% in seven conditions, all cardiometabolic, and was highest in coronary heart disease (92.0%). It was lowest in asthma (45.2%) and intellectual disability (46.7%), both still above the cohort average of 38.0%. Sex differences exceeded ten percentage points only in asthma, approaching it in intellectual disability and schizophrenia (all female>male).

### Scale and composition of pharmacogenetic prescribing

Across the study period 706.0 million prescriptions were issued for medicines with guidance for the four selected genes. Summed by gene these totalled 746.3 million: 321 million for *CYP2C19*, 223 million for *SLCO1B1*, 160 million for *CYP2D6* and 43 million for *CYP2C9*. Gene-specific totals exceed unique prescriptions because five tricyclic antidepressants have guidance for both *CYP2C19* and *CYP2D6*.

Prescribing was concentrated in a few medicines (Figure 1). Proton pump inhibitors were 53.7% of CYP2C19-related prescriptions, chiefly omeprazole and lansoprazole, antidepressants a further 38.3% and clopidogrel 7.9%. CYP2D6 prescribing was dominated by opioid analgesics (53.9%, chiefly co-codamol) and antidepressants (36.0%, chiefly amitriptyline). Warfarin (64.4%) and ibuprofen together were 83.9% of CYP2C9 prescribing. SLCO1B1 prescribing was entirely statins, atorvastatin and simvastatin comprising 92.5%.

**Figure 1.**
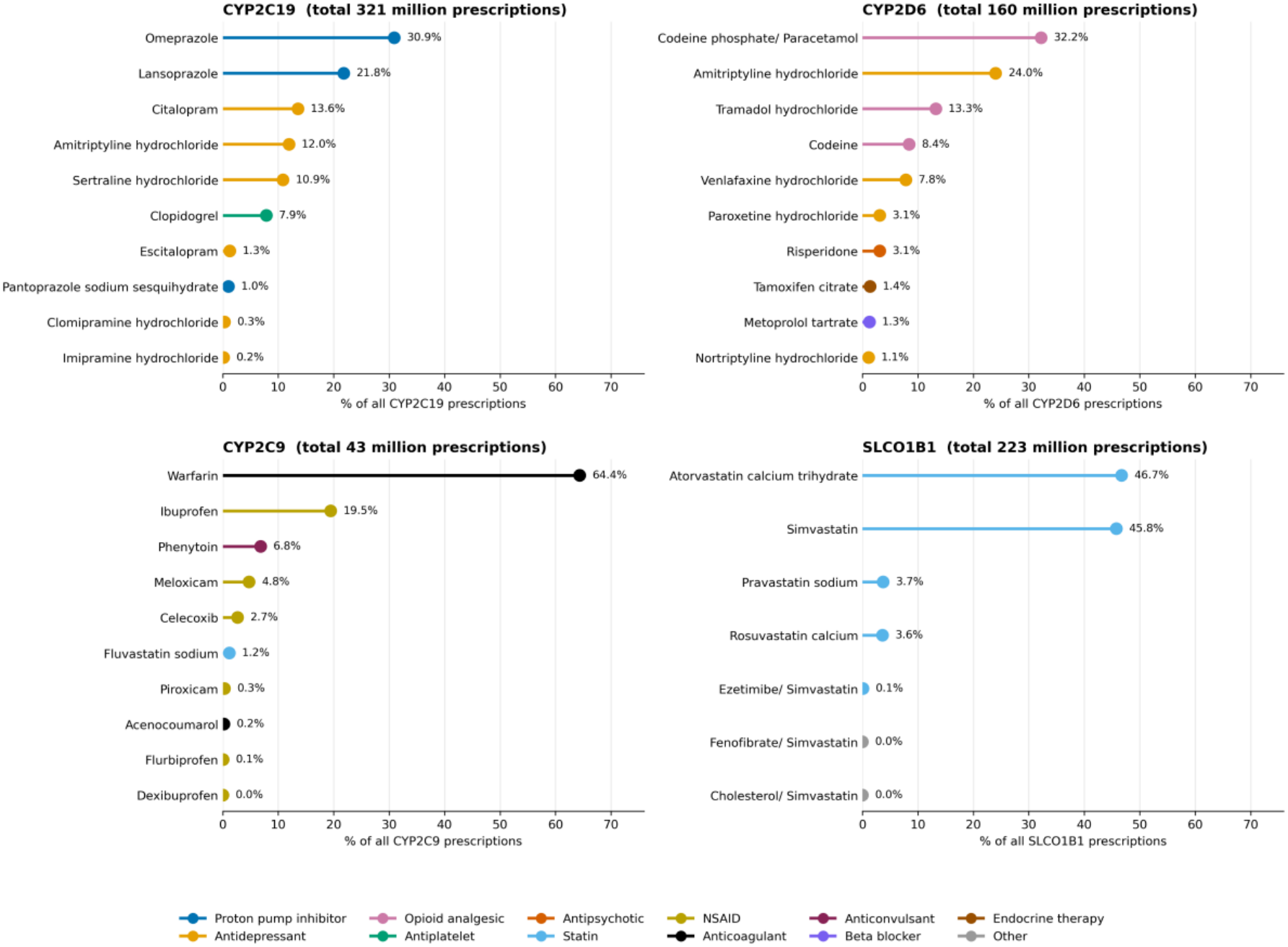
The ten most frequently prescribed medicines for each pharmacogene, as a percentage of all prescriptions attributed to that gene.

Prescribing rates by gene diverged over the study period (Supplementary Figure S2). CYP2C19-related prescribing rose about 2.5-fold, SLCO1B1 by about two thirds and CYP2D6 by about a third. CYP2C9 alone fell, by roughly two thirds from a mid-2010s peak to below its 2007 level. Individual drug-level trends (Supplementary Figure S3) show these patterns reflected substitution within therapeutic classes rather than changing treatment intensity: warfarin was replaced by direct oral anticoagulants, simvastatin by atorvastatin, CYP2C19 growth was driven by proton pump inhibitors and a more than ten-fold rise in sertraline, and falling opioid prescribing was offset by a doubling of amitriptyline.

### Prescribing across multiple pharmacogenes

Patients were often prescribed medicines relevant to more than one pharmacogene (Figure 2). The proportion of the cohort receiving medicines relevant to two or more rose from 4.9% of women and 2.5% of men at 18 to 39-years to about half of both by 75 to 84-years, falling slightly thereafter. Among patients prescribed a pharmacogenetic medicine, about 63% of those aged 75 to 84-years were prescribed medicines relevant to two or more genes. Fewer than 2% of the cohort at any age were prescribed medicines relevant to all four. The volume of prescribing per patient rose with age in parallel (Supplementary Figure S4). The proportion of the cohort receiving 12 or more prescriptions with pharmacogenetic guidance in the year rose from 5% of women and 2% of men at 18 to 39-years to over half of both by 75 to 84-years.

**Figure 2.**
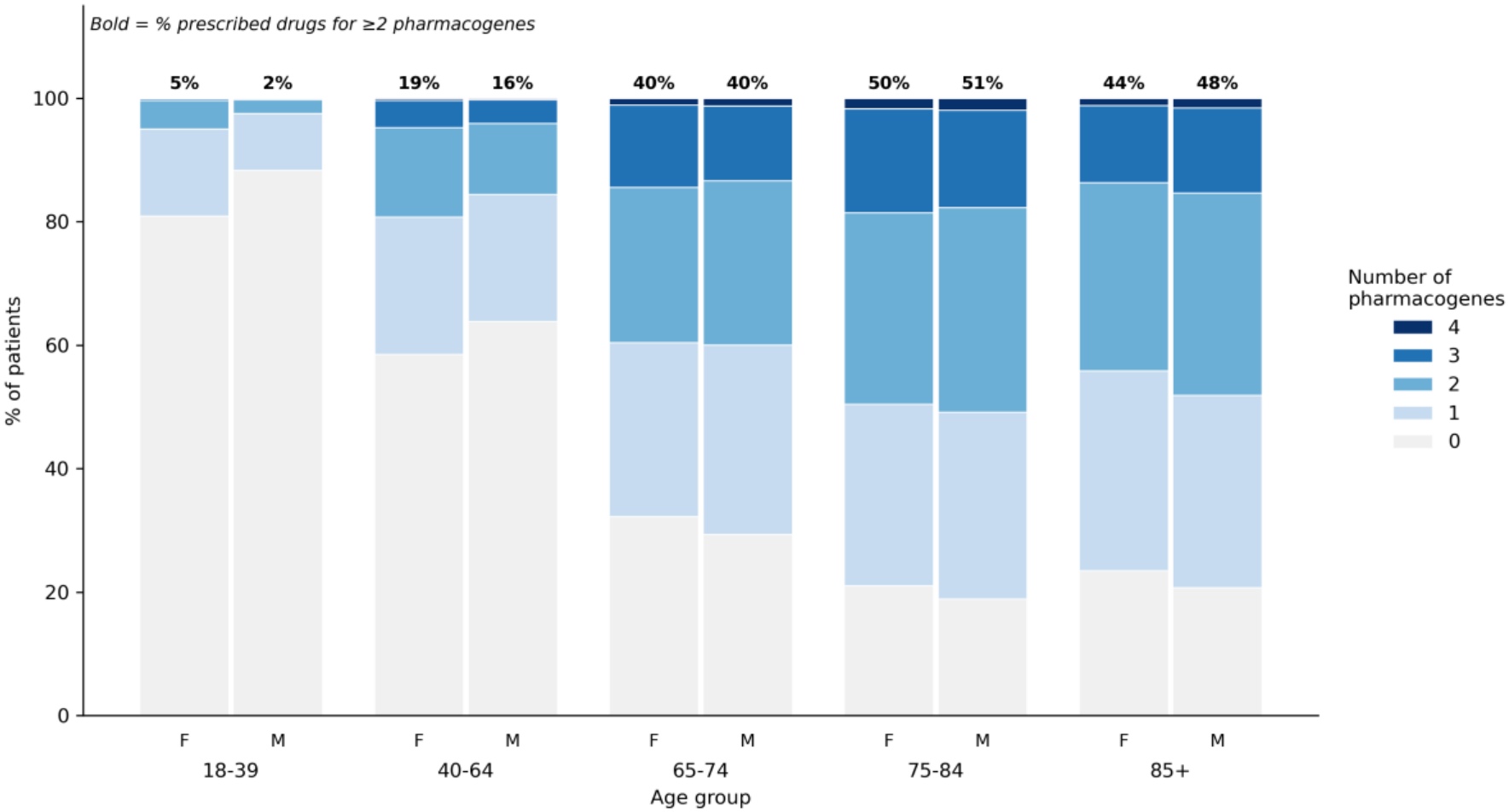
Number of pharmacogenes for which a patient was prescribed a relevant medicine during the most recent year of follow-up, by age group and sex.

**Figure 3.**
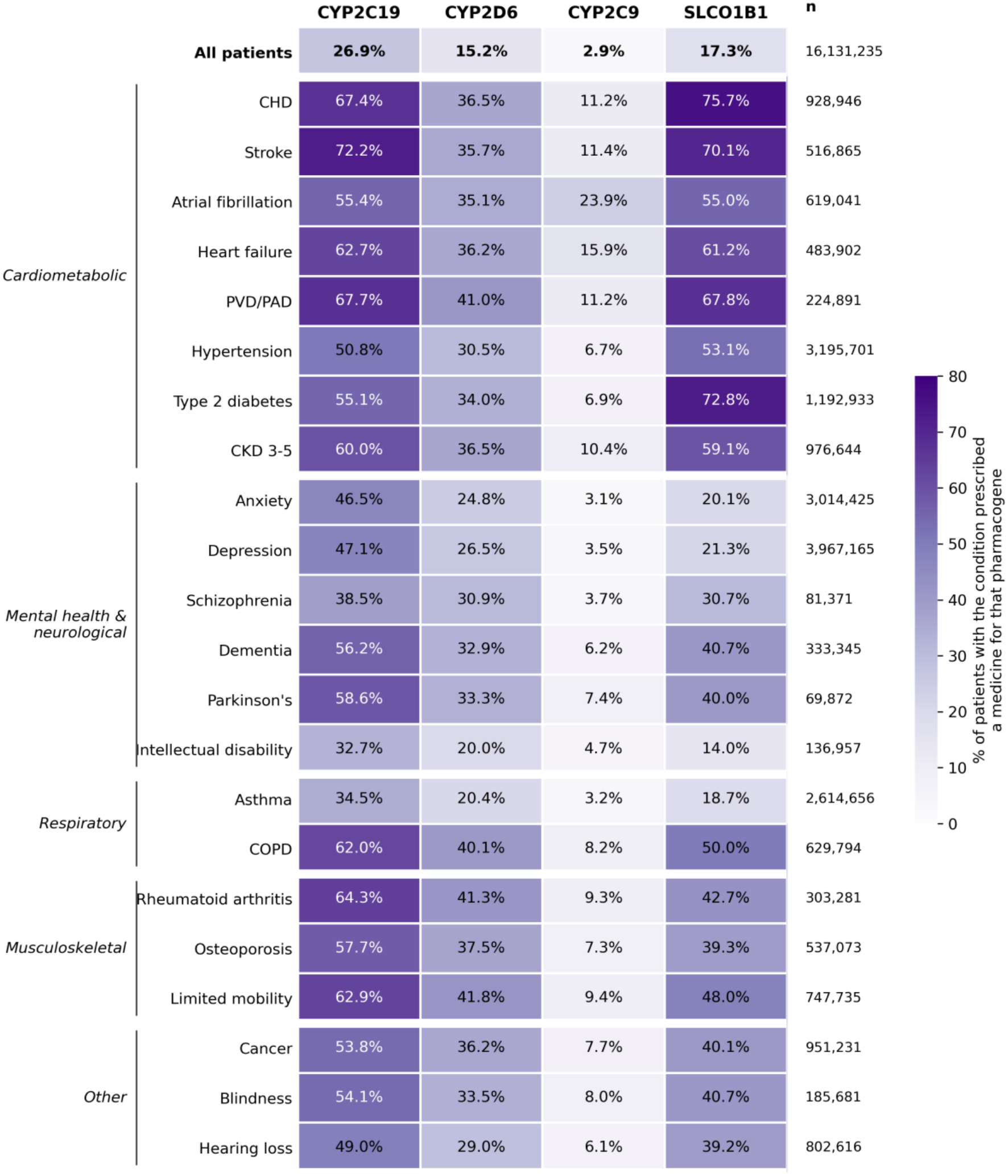
Percentage of patients with each long-term condition prescribed a medicine relevant to each pharmacogene during the most recent year of follow-up.

Pharmacogene relevance differed markedly by long-term condition (Figure 3). Across all 22 conditions, the proportion of patients prescribed medicines associated with each pharmacogene exceeded the corresponding cohort-wide proportion, with the sole exception of SLCO1B1 among patients with intellectual disability (14.0% vs 17.3%).

Individuals with cardiometabolic conditions were prescribed the highest number of medicines with pharmacogenetic guidance, dominated by SLCO1B1 and CYP2C19. For patients with coronary heart disease, 75% of individuals received a medicine with SLCO1B1-related guidance and 67.4% received a medicine with CYP2C19-related guidance. The proportion of individuals with SLCO1B1-related guidance was 72.8% for patients with type 2 diabetes. 72.2% of patients who had been diagnosed with a stroke had guidance related to CYP2C19. Atrial fibrillation was the only condition where CYP2C9 approached a quarter of patients (23.9%), an eight-fold enrichment over the cohort-wide 2.9% and the largest relative concentration of any gene–condition pair, reflecting warfarin use in this patient group. Individuals with anxiety and depression were more likely to have prescriptions with CYP2C19 and CYP2D6 related guidance, while remaining near baseline for SLCO1B1, though this did not extend to schizophrenia, dementia or Parkinson’s disease, where SLCO1B1 reached 30 to 40%. CYP2C19 was relevant to the largest proportion of patients for most of the 22 conditions, whereas SLCO1B1 predominated in type 2 diabetes, coronary heart disease and hypertension.

### Patient characteristics associated with pharmacogenetic prescribing

Separate models were fitted for women (n = 8,172,967) and men (n = 7,958,268), adjusted for age, ethnicity, deprivation, region and all recorded long-term conditions (Figure 4). Given the cohort size, confidence intervals were narrow and almost all associations significant, so interpretation focuses on magnitude. Age showed an inverted U-shaped relationship in both sexes, adjusted odds ratios peaking at 75 to 84-years (5.97 in women and 7.38 in men, relative to 18 to 39-years) before falling by 39% in women and 42% in men at age 85-years and over. Associations with age were stronger in men at every band.

**Figure 4.**
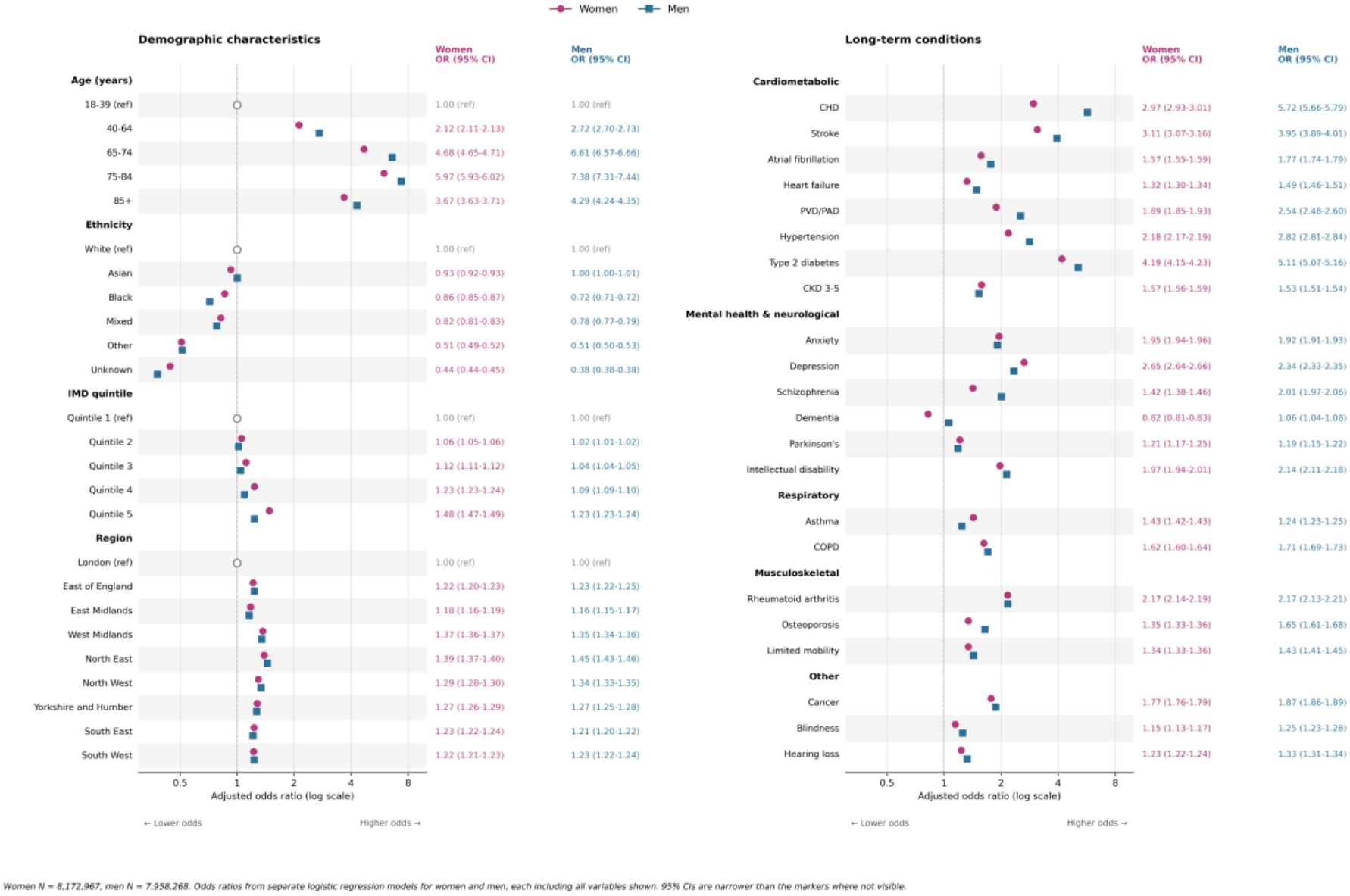
Adjusted associations between patient characteristics and pharmacogenetic prescribing in the most recent year of follow-up, by sex. Odds ratios (OR) with 95% confidence intervals (CI) are from separate logistic regression models for women (n = 8,172,967) and men (n = 7,958,268), each including all variables shown. CHD, coronary heart disease; CKD, chronic kidney disease; COPD, chronic obstructive pulmonary disease; IMD, Index of Multiple Deprivation; PVD/PAD, peripheral vascular disease/peripheral arterial disease; ref, reference category.

Adjustment turned the deprivation relationship into a clean gradient rising to quintile 5, markedly steeper in women (OR 1.48) than men (1.23). All regions showed higher odds than London, greatest in the North East (1.39 women, 1.45 men) and West Midlands (1.37, 1.35). Odds were lower than for White patients in every other ethnic group except Asian men (1.00), and lowest where ethnicity was unrecorded (0.44 women, 0.38 men).

Cardiometabolic conditions were the strongest clinical predictors and showed the widest sex differences, most markedly coronary heart disease (5.72 in men, 2.97 in women) and type 2 diabetes (5.11 and 4.19). Depression was more strongly associated in women (2.65) than men (2.34), schizophrenia the reverse (2.01 in men, 1.42 in women). Dementia alone was associated with reduced odds, in women only (0.82).

### Targeting strategies for pharmacogenetic testing

Medicines with relevant pharmacogenetic guidance were concentrated among patients with greater existing medication burden. Adults meeting the criterion of three or more medicines (of any kind) accounted for 34.7% of the cohort but received 90.7% of prescriptions with pharmacogenetic guidance during their most recent year of follow-up. This criterion also identified 71.9% of patients receiving at least one such medicine. Other age- and morbidity-based criteria identified differing proportions of patients and prescriptions (Supplementary Table S1). These findings describe the distribution of observed prescribing rather than the effectiveness of testing patients selected using these criteria.

### Estimated opportunities for pharmacogenetic-guided prescribing

The proportion carrying a predicted non-normal phenotype varied by gene and ancestry (Table 3), highest for CYP2C19 (Asian 68.1%, Black 64.2%, White 60.4%) and lowest for SLCO1B1 (Asian 16.1%, Black 4.5%, White 34.2%). Applied to observed prescribing, an estimated 350.5 million prescriptions were for medicines where genotype could have informed choice or dose.

**Table 3.**
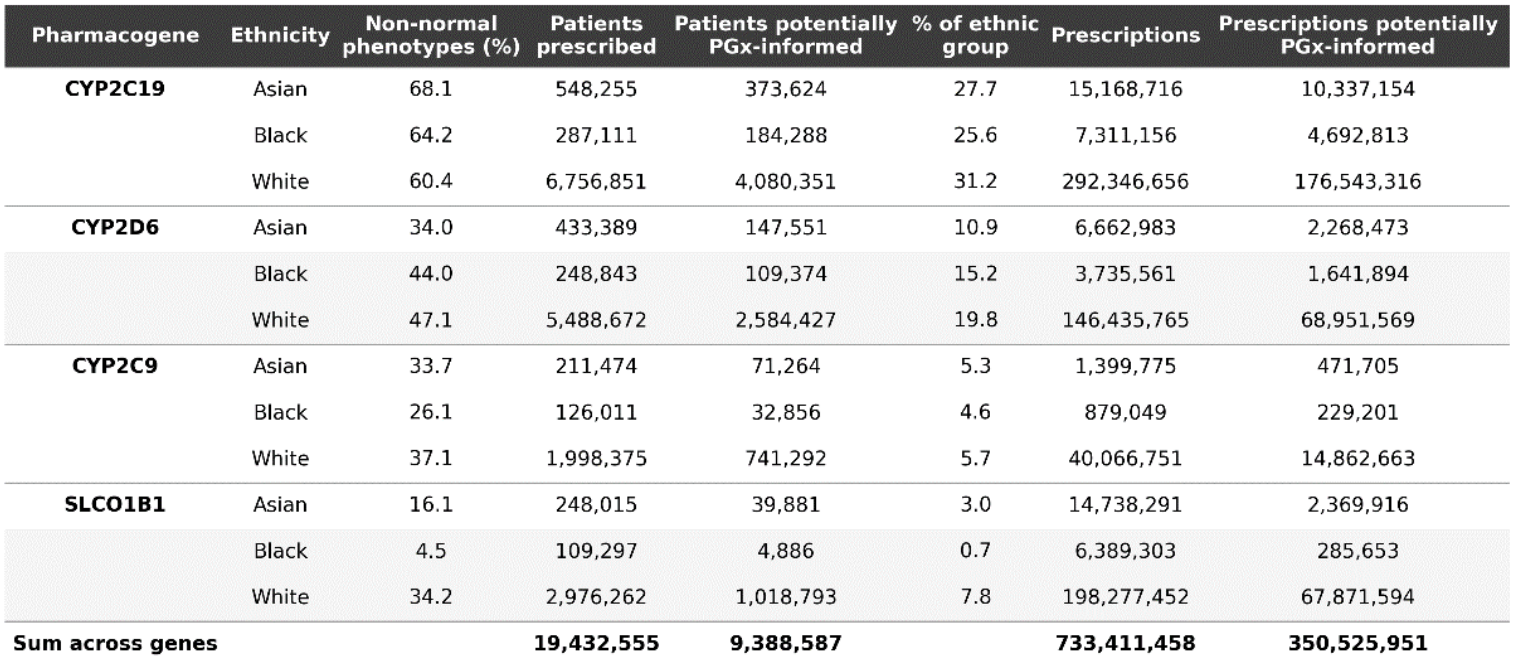
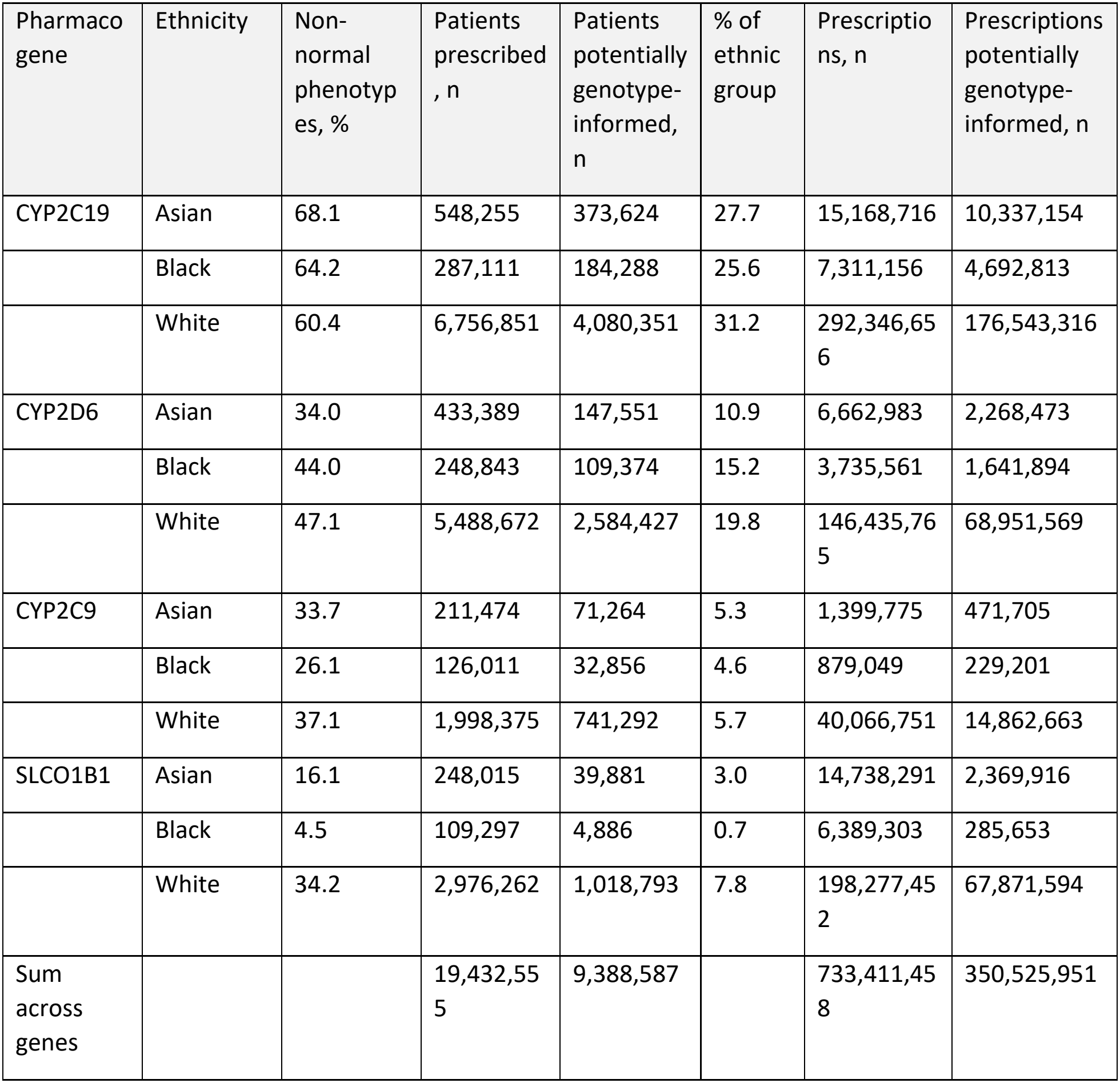
Estimated prescribing that could have been informed by pharmacogenetic testing, by pharmacogene and ethnicity.

| **Pharmacogene** | **Ethnicity** | **Non-normal phenotypes (%)** | **Patients prescribed** | **Patients potentially PGx-informed** | **% of ethnic group** | **Prescriptions** | **Prescriptions potentially PGx-informed** |
|---|---|---|---|---|---|---|---|
| **CYP2C19** | Asian | 68.1 | 548,255 | 373,624 | 27.7 | 15,168,716 | 10,337,154 |
|  | Black | 64.2 | 287,111 | 184,288 | 25.6 | 7,311,156 | 4,692,813 |
|  | White | 60.4 | 6,756,851 | 4,080,351 | 31.2 | 292,346,656 | 176,543,316 |
| **CYP2D6** | Asian | 34.0 | 433,389 | 147,551 | 10.9 | 6,662,983 | 2,268,473 |
|  | Black | 44.0 | 248,843 | 109,374 | 15.2 | 3,735,561 | 1,641,894 |
|  | White | 47.1 | 5,488,672 | 2,584,427 | 19.8 | 146,435,765 | 68,951,569 |
| **CYP2C9** | Asian | 33.7 | 211,474 | 71,264 | 5.3 | 1,399,775 | 471,705 |
|  | Black | 26.1 | 126,011 | 32,856 | 4.6 | 879,049 | 229,201 |
|  | White | 37.1 | 1,998,375 | 741,292 | 5.7 | 40,066,751 | 14,862,663 |
| **SLCO1B1** | Asian | 16.1 | 248,015 | 39,881 | 3.0 | 14,738,291 | 2,369,916 |
|  | Black | 4.5 | 109,297 | 4,886 | 0.7 | 6,389,303 | 285,653 |
|  | White | 34.2 | 2,976,262 | 1,018,793 | 7.8 | 198,277,452 | 67,871,594 |
| **Sum across genes** |  |  | **19,432,555** | **9,388,587** |  | **733,411,458** | **350,525,951** |
| Pharmacogene | Ethnicity | Non-normal phenotypes, % | Patients prescribed, n | Patients potentially genotype-informed, n | % of ethnic group | Prescriptions, n | Prescriptions potentially genotype-informed, n |
| CYP2C19 | Asian | 68.1 | 548,255 | 373,624 | 27.7 | 15,168,716 | 10,337,154 |
|  | Black | 64.2 | 287,111 | 184,288 | 25.6 | 7,311,156 | 4,692,813 |
|  | White | 60.4 | 6,756,851 | 4,080,351 | 31.2 | 292,346,656 | 176,543,316 |
| CYP2D6 | Asian | 34.0 | 433,389 | 147,551 | 10.9 | 6,662,983 | 2,268,473 |
|  | Black | 44.0 | 248,843 | 109,374 | 15.2 | 3,735,561 | 1,641,894 |
|  | White | 47.1 | 5,488,672 | 2,584,427 | 19.8 | 146,435,765 | 68,951,569 |
| CYP2C9 | Asian | 33.7 | 211,474 | 71,264 | 5.3 | 1,399,775 | 471,705 |
|  | Black | 26.1 | 126,011 | 32,856 | 4.6 | 879,049 | 229,201 |
|  | White | 37.1 | 1,998,375 | 741,292 | 5.7 | 40,066,751 | 14,862,663 |
| SLCO1B1 | Asian | 16.1 | 248,015 | 39,881 | 3.0 | 14,738,291 | 2,369,916 |
|  | Black | 4.5 | 109,297 | 4,886 | 0.7 | 6,389,303 | 285,653 |
|  | White | 34.2 | 2,976,262 | 1,018,793 | 7.8 | 198,277,452 | 67,871,594 |
| Sum across genes |  |  | 19,432,555 | 9,388,587 |  | 733,411,458 | 350,525,951 |

Expressed as a proportion of each ethnic group, the share whose prescribing could have been informed by genotype during the study period was lower in Asian and Black patients than in White patients for all four genes: CYP2C19 (Asian 27.7%, Black 25.6%, White 31.2%), CYP2D6 (Asian 10.9%, Black 15.2%, White 19.8%), CYP2C9 (Asian 5.3%, Black 4.6%, White 5.7%) and SLCO1B1 (Asian 3.0%, Black 0.7%, White 7.8%). Only for CYP2C19 is this ordering inverted relative to phenotype frequency; for the other three, non-normal phenotypes are themselves most common in White patients.

## Discussion

Of 16.1 million eligible adults in CPRD Aurum, 38.0% received a medicine with pharmacogenetic prescribing guidance in their most recent year of follow-up (95.4 million prescriptions). Across the study period, 60.6% received at least one such medicine (706 million prescriptions), of which an estimated 350.5 million could have had medicine choice or dosing informed by genotype, based on ethnicity-specific CPIC genotype frequencies.

The relative importance of individual pharmacogenes varied by clinical condition. CYP2C19 was relevant to the largest proportion of patients for most conditions, whereas SLCO1B1 was more relevant in type 2 diabetes, coronary heart disease and hypertension because of the high use of statins. In atrial fibrillation, CYP2C9 was eight times more common among relevant prescribing than in the overall study population, driven primarily by warfarin prescribing. These differences suggest that single-gene testing would need to be tailored to individual conditions and could miss opportunities in patients with multimorbidity. Among patients aged 75–84 years, approximately 63% received medicines associated with two or more pharmacogenes. The NHS 10 Year Health Plan commits to exploring the integration of pharmacogenetic testing through the age-based NHS Health Check.[10] However, our exploratory analysis suggests that existing medication burden rather than age alone, may provide a more efficient approach to identifying patients at the population scale for testing.

To capture more than approximately two-thirds of observed pharmacogenetic prescribing, selecting adults receiving three or more medicines achieved greater coverage per test than any age- or condition-based strategy examined. However, this approach may limit opportunities for pre-emptive intervention, as many pharmacogenetic medicines may already have been initiated by the time patients meet the polypharmacy threshold. Given that much pharmacogenetic guidance focuses on treatment initiation, the clinical benefit of testing at this stage may be lower than that achieved through earlier testing. These findings therefore highlight the need to balance testing efficiency against the opportunity to inform prescribing decisions before treatment initiation. Further research is needed to assess prospective prescribing opportunities, clinical benefits, costs and equitable access before these findings can inform implementation decisions.

Targeted pharmacogenetic testing programmes should avoid exacerbating existing healthcare inequalities. In adjusted analyses, patients of White ethnicity were more likely to receive prescriptions for which pharmacogenetic information could inform drug choice or dosing. These differences may reflect variation in prescribing patterns, disease prevalence or healthcare access, and do not necessarily indicate greater clinical benefit from testing. Eligibility criteria should therefore be assessed for their potential to reinforce ethnic disparities, with equitable access and uptake monitored by ethnicity from the outset.

### Strengths and limitations

The study covers 16.1 million adults across 18 years. The study describes most recent prescribing practice as well as measures across the 18-year period. Restricting to ClinPGx recommendation means the estimates describe prescribing that could have been acted on. Analysing the four pharmacogenes together informs whether a panel or a single-gene test is needed. Eight targeting strategies were compared. Using data on population genetic variant frequency by ancestry, we described the proportion of patients and number of prescriptions pharmacogenetic testing may have informed over the study period by ethnic group.

Several limitations apply. CPRD Aurum covers English general practices using a single clinical system. The outcome window is each patient’s most recent year, which for the 8.2% who died is their last year of life. For the decedents, prescribing was 82.8% against 34.0% among those who remained registered, so the cohort figure of 38.0% overstates prescribing in a stable population. Excluding decedents left the direction of every association unchanged (Supplementary Table S2). No genotype data were available.

The ancestry estimates are recorded ethnicity as a proxy for genetic ancestry, and on CPIC reference frequencies derived from populations in which non-European groups are under-represented, so they are least certain for the groups the equity argument concerns. Prescribing was ascertained in primary care only; data on over-the-counter and hospital-prescribed medicines were unavailable. The coverage figures assume complete uptake and say nothing about test performance or cost; evidence on the cost-effectiveness of pharmacogenetic testing has been reviewed elsewhere.[17] Finally, prescriptions issued are not always dispensed or taken.

## Conclusion

Medicines with actionable pharmacogenetic guidance are prescribed to a substantial number of adults each year and to most older adults, and most of those patients receive medicines relevant to more than one pharmacogene. Testing targeted on existing polypharmacy would cover the large majority of this prescribing while testing around a third of adults, although this does not account for the magnitude of clinical benefit. Differences in prescribing patterns across population groups should be considered when designing and implementing strategies for pharmacogenetic testing to ensure equitable access.

## Data Availability

This study is based on data from the Clinical Practice Research Datalink (CPRD), obtained under the University of Oxford's multi-study licence from the UK Medicines and Healthcare products Regulatory Agency. Due to licensing restrictions, the data cannot be shared by the authors. Researchers can apply for access to CPRD data via www.cprd.com, subject to protocol approval through CPRD's Research Data Governance process. All aggregate results produced in the present study are contained in the manuscript and its supplementary material.

https://github.com/ndpchs-cprd/25_005145/blob/main/Codelists/Medication_List

## Acknowledgements

This study is funded by the NIHR Research for Patient Benefit Programme (NIHR207939). The views expressed are those of the authors and not necessarily those of the NIHR or the Department of Health and Social Care. K.P., V.S., W.G.N. and J.H.M. are supported by the NHS England Genomics Programme through the Pharmacogenetics and Medicines Optimisation Network of Excellence. Claude (Anthropic), an artificial intelligence tool, was used to check analytical code and to assist with editing the manuscript and reducing word count. The authors reviewed all content and take full responsibility for it.

## Conflict of interest statement

V.S., W.G.N. and J.H.M. are co-founders of an early-stage health technology start-up, Fava Health Ltd. W.G.N. is on the Clinical Advisory Board of Illumina. P.D. reports consulting advice, unrelated to the present work, for Novo Nordisk Research & Development UK Limited. All other authors declare no conflicts of interest.

## Funding information

NIHR Research for Patient Benefit Programme, grant NIHR207939. NHS England Genomics Programme, Pharmacogenetics and Medicines Optimisation Network of Excellence (V.S., W.G.N., J.H.M., K.P.).

## Data availability statement

The data were obtained from CPRD under a multi-site licence and cannot be shared by the authors. Researchers can apply to CPRD for access (https://www.cprd.com). Code lists and analysis scripts are available on the <u>project GitHub repository</u>.

## Author contributions

PD and CWD conceived the study. PD, CWD, MS, CB, HW, VS, JHM, KP, WGN and TT contributed to the study design. RV and MM developed the code lists and IE and CWD managed the data extraction and curation. CWD wrote the analysis code, performed the statistical analysis, produced the figures and tables and wrote the first draft of the manuscript. PD supervised the study. PD and CWD obtained the funding. All authors reviewed and edited the manuscript and approved the final version. CWD is guarantor.

## Editable tables for submission

These are the plain, editable versions of Tables 1 to 3 that BJCP requires at submission. The formatted versions appear in the Results above.

## Supporting information

**Figure 5.**
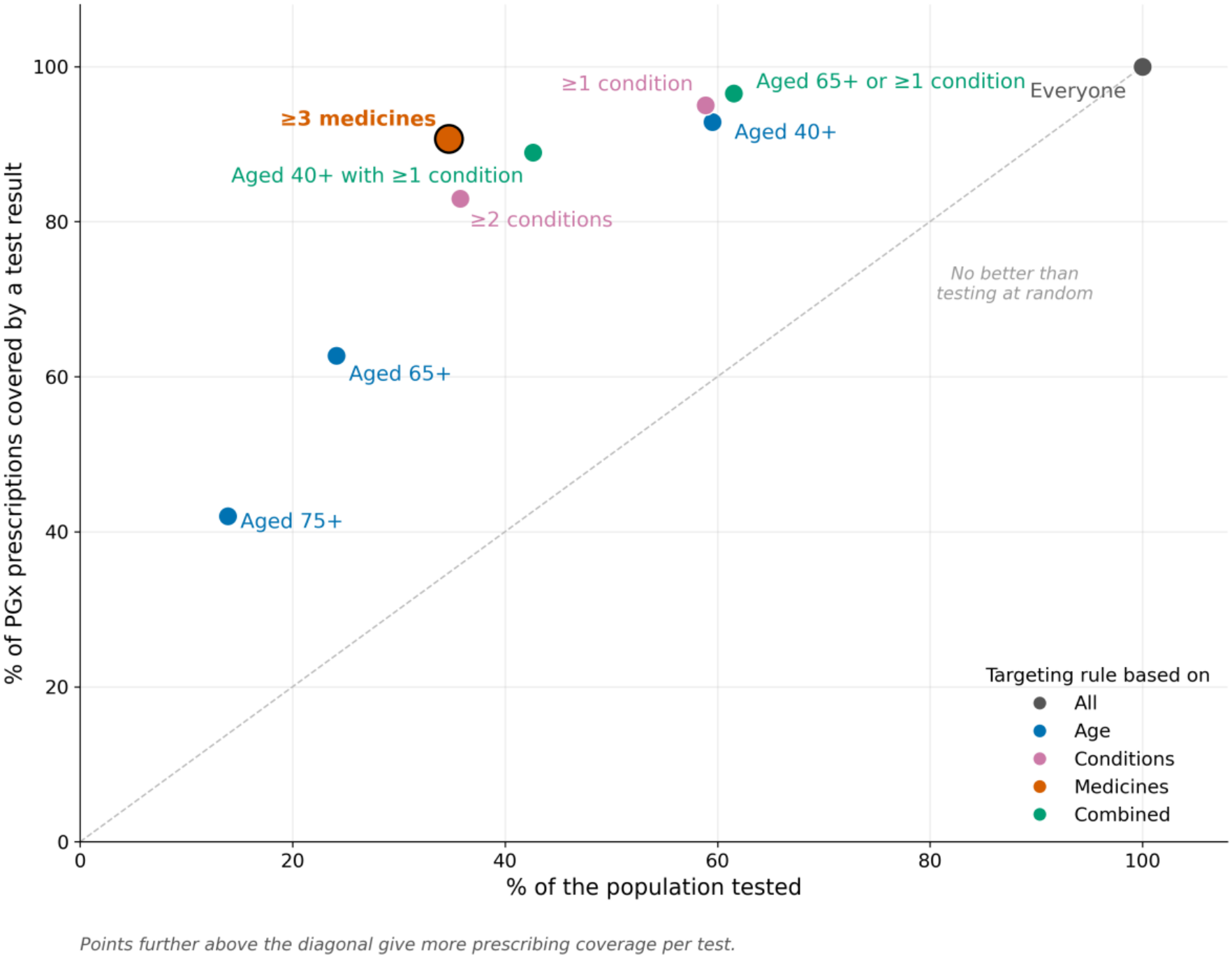
Efficiency of alternative targeting rules for pre-emptive pharmacogenetic testing. Points further above the diagonal give more prescribing coverage per test.

**Supplementary Figure S1.**
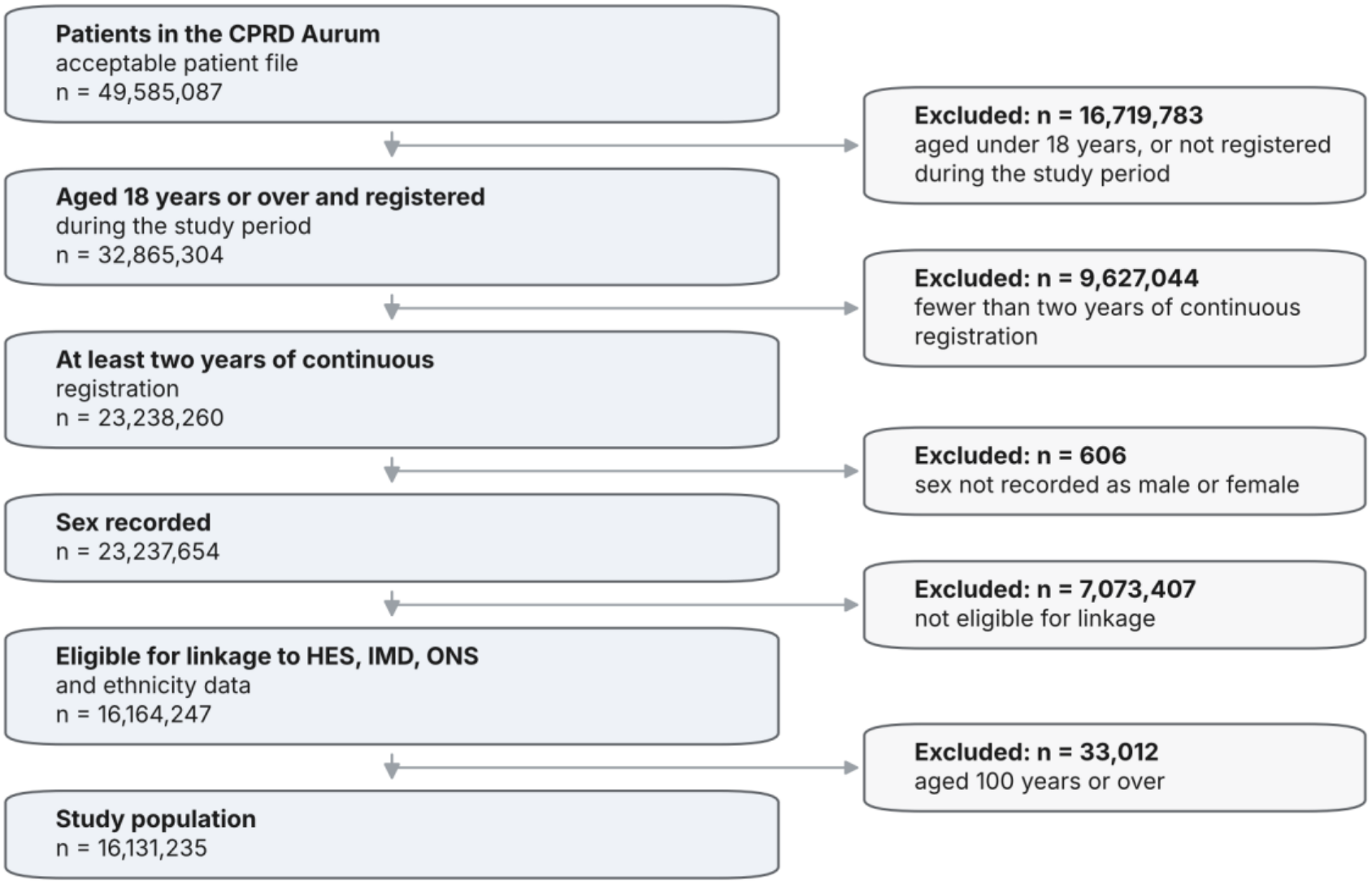
Derivation of the study population from the CPRD Aurum acceptable patient file.

**Supplementary Figure S2.**
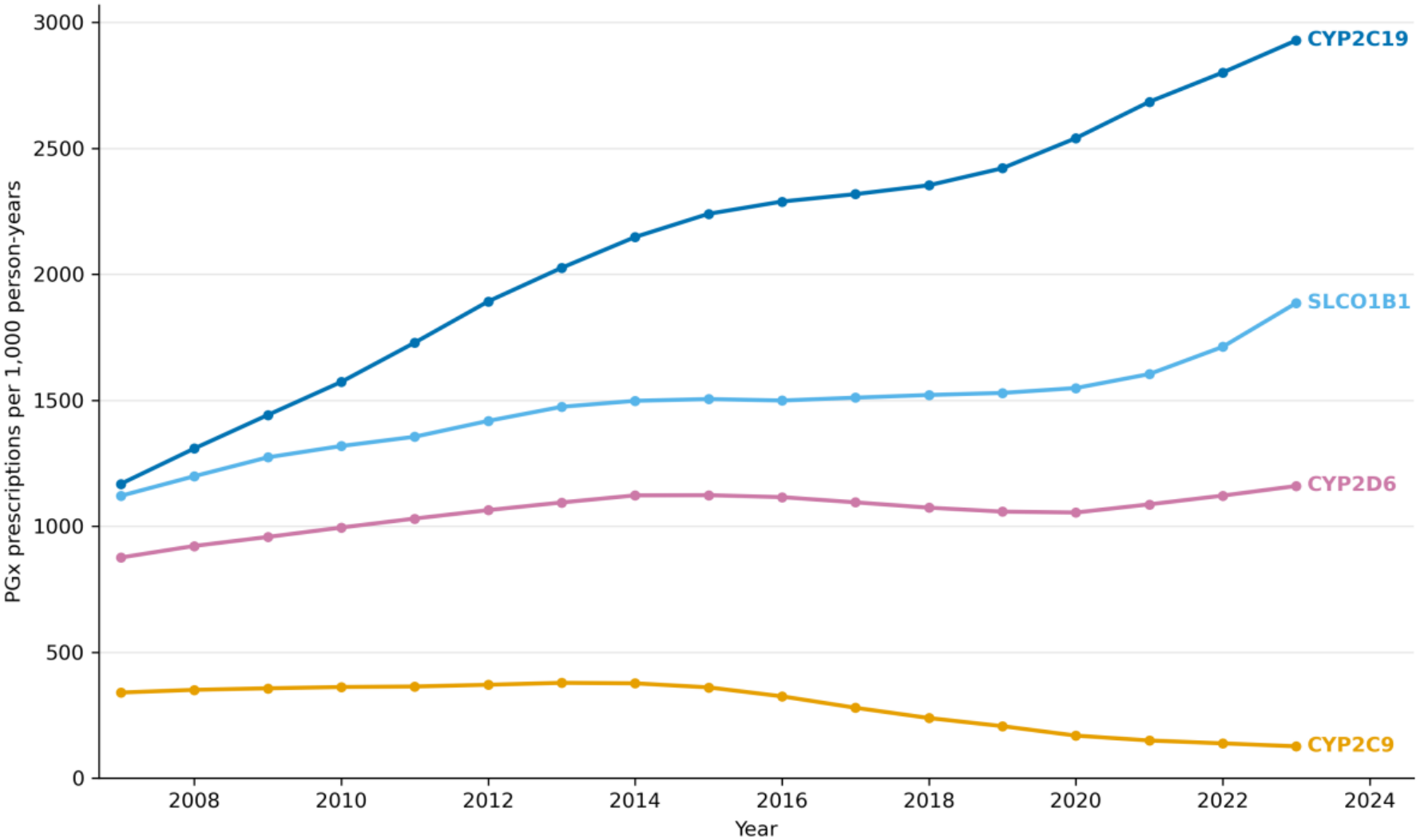
Pharmacogenetic prescribing rate per 1,000 person-years by pharmacogene, 2007 to 2023. Partial calendar years at each end of the study period are excluded.

**Supplementary Figure S3.**
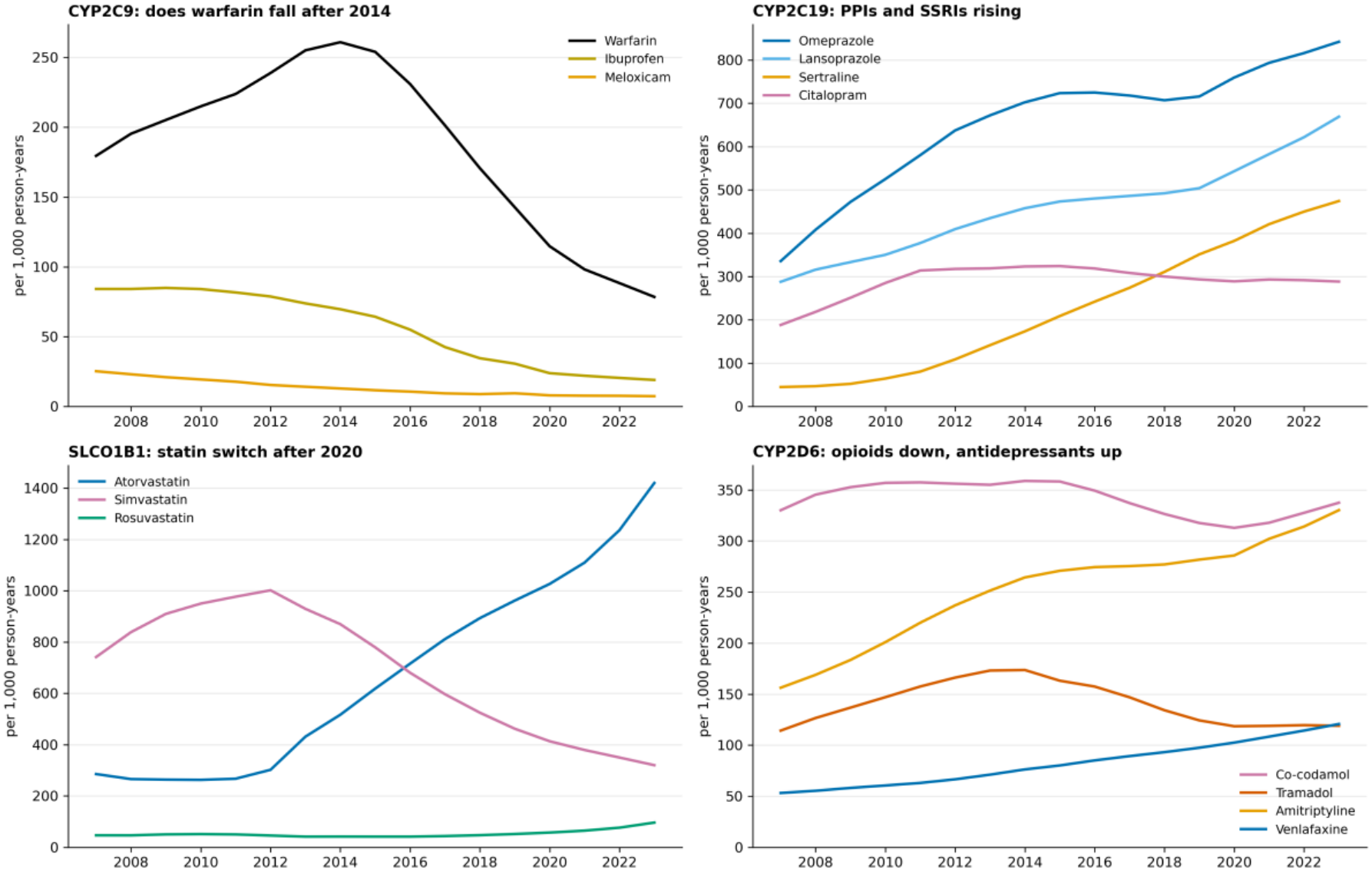
Prescribing rate per 1,000 person-years for individual medicines, 2007 to 2023, by pharmacogene.

**Supplementary Figure S4.**
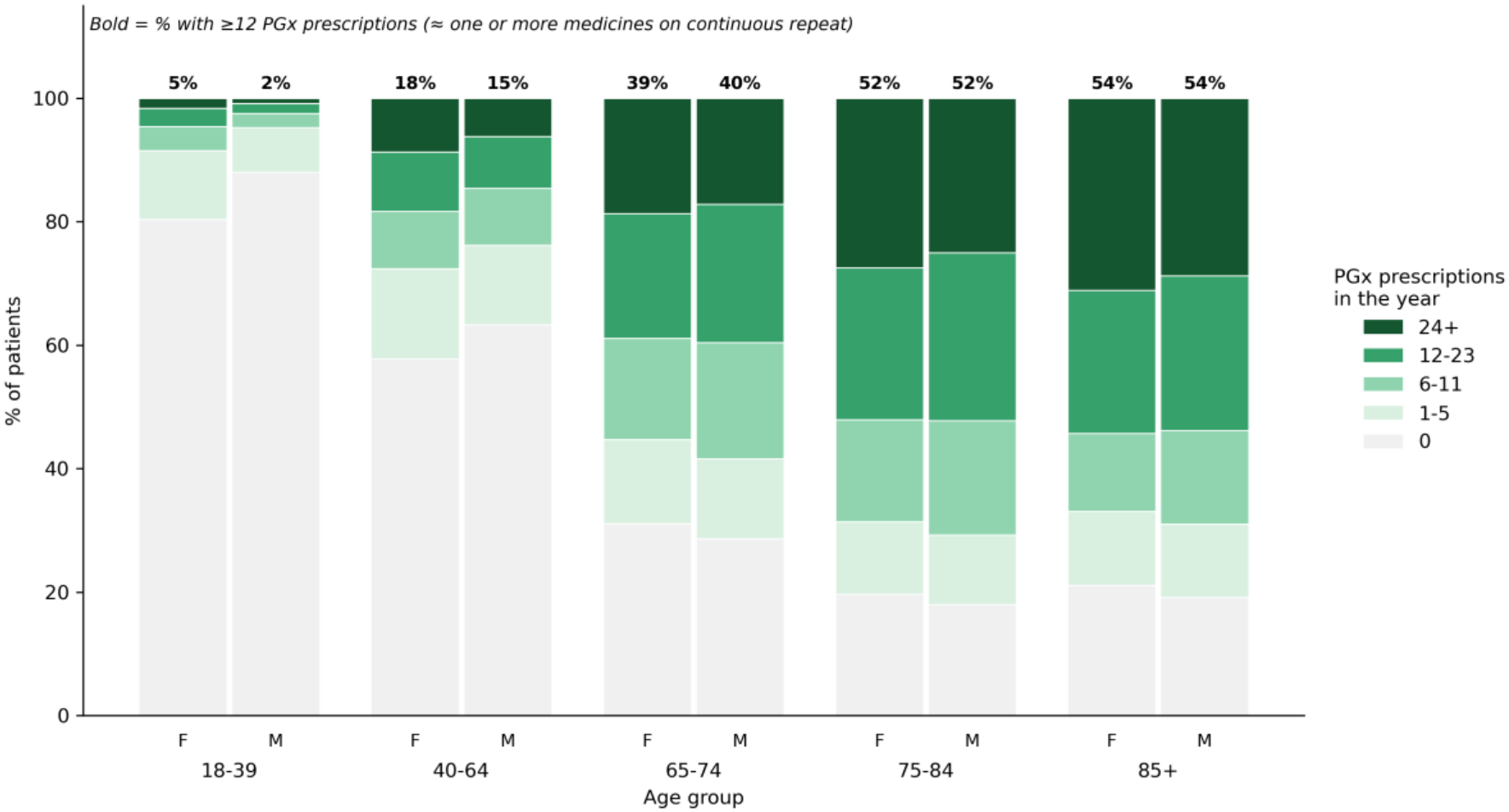
Number of pharmacogenetic prescriptions received during the most recent year of follow-up, by age group and sex.

**Supplementary Figure S5.**
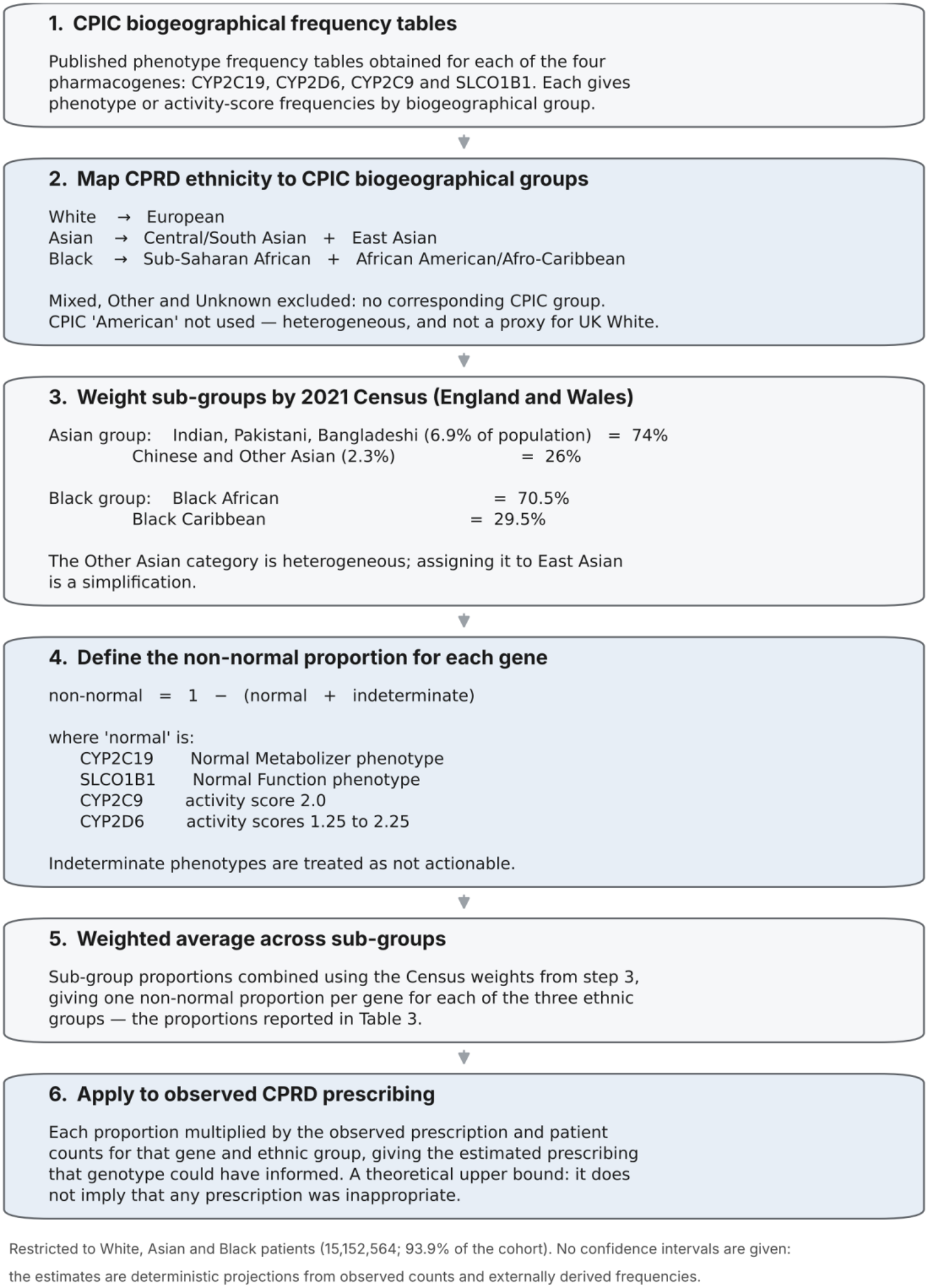
Derivation of the ancestry-specific proportions of non-normal metabolisers and transporters used to estimate potentially genotype-informed prescribing.

**Supplementary Table S1.** Coverage of pharmacogenetic prescribing and of prescribed patients under each targeting strategy, in the most recent year of follow-up.

| Strategy | Adults tested, n | Adults tested, % | Pharmacogenetic prescriptions covered, % | Prescribed patients covered, % | Tests per 1,000 prescriptions covered | Tests per patient covered | Efficiency ratio |
|---|---|---|---|---|---|---|---|
| Age 75 and over | 2,241,214 | 13.9 | 42.0 | 28.9 | 55.9 | 1.3 | 3.0 |
| Age 65 and over | 3,889,023 | 24.1 | 62.7 | 47.5 | 65.0 | 1.3 | 2.6 |
| Three or more medicines of any kind | 5,599,831 | 34.7 | 90.7 | 71.9 | 64.7 | 1.3 | 2.6 |
| Two or more long-term conditions | 5,768,664 | 35.8 | 83.0 | 66.1 | 72.9 | 1.4 | 2.3 |
| Age 40 and over with at least one long-term condition | 6,877,691 | 42.6 | 88.9 | 74.6 | 81.1 | 1.5 | 2.1 |
| At least one long-term condition | 9,498,542 | 58.9 | 95.0 | 86.4 | 104.8 | 1.8 | 1.6 |
| Age 40 and over | 9,599,399 | 59.5 | 92.8 | 83.5 | 108.4 | 1.9 | 1.6 |
| Age 65 and over, or at least one long-term condition | 9,927,111 | 61.5 | 96.6 | 89.0 | 107.8 | 1.8 | 1.6 |
| All adults (universal testing) | 16,131,235 | 100.0 | 100.0 | 100.0 | 169.1 | 2.6 | 1.0 |

Cohort of 16,131,235 adults, of whom 6,129,008 were prescribed a pharmacogenetic medicine in the year, receiving 95,414,399 pharmacogenetic prescriptions. Efficiency ratio = percentage of prescriptions covered divided by percentage of adults tested. Strategies are ordered by the percentage of adults tested.

**Supplementary Table S2.** Adjusted associations between patient characteristics and pharmacogenetic prescribing in the most recent year of follow-up, by sex, restricted to patients who did not die during follow-up.

|  | **Characteristic** | **Women, OR (95% CI)** | **Men, OR (95% CI)** |
|---|---|---|---|
| **Age (ref. 18-39)** | 40-64 | 2.03 (2.02-2.04) | 2.56 (2.55-2.58) |
|  | 65-74 | 4.30 (4.27-4.33) | 5.98 (5.94-6.03) |
|  | 75-84 | 5.43 (5.39-5.48) | 6.59 (6.52-6.66) |
|  | 85 and over | 2.98 (2.95-3.02) | 3.46 (3.40-3.52) |
| **Ethnicity (ref. White)** | Asian | 0.94 (0.93-0.95) | 1.03 (1.02-1.03) |
|  | Black | 0.87 (0.86-0.88) | 0.73 (0.72-0.73) |
|  | Mixed | 0.83 (0.82-0.84) | 0.80 (0.78-0.81) |
|  | Other | 0.52 (0.50-0.53) | 0.53 (0.51-0.54) |
|  | Unrecorded | 0.44 (0.43-0.44) | 0.38 (0.37-0.38) |
| **IMD (ref. 1, least deprived)** | Quintile 2 | 1.06 (1.05-1.06) | 1.01 (1.01-1.02) |
|  | Quintile 3 | 1.11 (1.11-1.12) | 1.04 (1.03-1.05) |
|  | Quintile 4 | 1.23 (1.23-1.24) | 1.08 (1.08-1.09) |
|  | Quintile 5 (most deprived) | 1.48 (1.47-1.49) | 1.22 (1.22-1.23) |
| **Region (ref. London)** | East of England | 1.22 (1.21-1.23) | 1.23 (1.22-1.25) |
|  | East Midlands | 1.18 (1.16-1.19) | 1.15 (1.13-1.16) |
|  | West Midlands | 1.38 (1.37-1.38) | 1.35 (1.35-1.36) |
|  | North East | 1.40 (1.39-1.42) | 1.44 (1.42-1.45) |
|  | North West | 1.30 (1.29-1.30) | 1.33 (1.33-1.34) |
|  | Yorkshire and Humber | 1.27 (1.25-1.28) | 1.25 (1.24-1.27) |
|  | South East | 1.23 (1.22-1.23) | 1.20 (1.19-1.21) |
|  | South West | 1.23 (1.22-1.24) | 1.23 (1.22-1.24) |
| **Long-term conditions** | Anxiety | 2.00 (1.99-2.01) | 1.97 (1.96-1.98) |
|  | Asthma | 1.44 (1.43-1.45) | 1.26 (1.25-1.27) |
|  | Atrial fibrillation | 1.57 (1.55-1.60) | 1.81 (1.79-1.84) |
|  | Blindness | 1.20 (1.18-1.23) | 1.30 (1.27-1.33) |
|  | Cancer | 1.51 (1.49-1.52) | 1.52 (1.51-1.54) |
|  | Coronary heart disease | 3.33 (3.28-3.38) | 6.71 (6.62-6.80) |
|  | Chronic kidney disease | 1.71 (1.69-1.73) | 1.70 (1.67-1.72) |
|  | COPD | 1.59 (1.57-1.61) | 1.67 (1.65-1.69) |
|  | Dementia | 0.88 (0.87-0.90) | 1.16 (1.14-1.19) |
|  | Depression | 2.73 (2.72-2.74) | 2.40 (2.39-2.41) |
|  | Type 2 diabetes | 4.60 (4.55-4.64) | 5.65 (5.60-5.70) |
|  | Hearing loss | 1.27 (1.26-1.29) | 1.38 (1.36-1.39) |
|  | Heart failure | 1.34 (1.31-1.36) | 1.52 (1.49-1.54) |
|  | Hypertension | 2.29 (2.27-2.30) | 3.03 (3.01-3.05) |
|  | Intellectual disability | 1.87 (1.83-1.91) | 2.09 (2.05-2.13) |
|  | Limited mobility | 1.49 (1.47-1.51) | 1.60 (1.57-1.62) |
|  | Osteoporosis | 1.37 (1.35-1.38) | 1.69 (1.64-1.73) |
|  | Parkinson's disease | 1.26 (1.21-1.32) | 1.30 (1.25-1.34) |
|  | Peripheral vascular disease | 1.89 (1.85-1.94) | 2.69 (2.62-2.76) |
|  | Rheumatoid arthritis | 2.29 (2.26-2.32) | 2.31 (2.26-2.36) |
|  | Schizophrenia | 1.43 (1.39-1.47) | 2.04 (1.99-2.08) |
|  | Stroke | 3.84 (3.76-3.91) | 4.73 (4.64-4.82) |

Patients who died during follow-up excluded (n = 1,319,395). Women n = 7,515,672, men n = 7,296,168.
Adjusted odds ratios with 95% confidence intervals, mutually adjusted for all characteristics shown.

## Notes

### Author Declarations

East Midlands Derby Research Ethics Committee of the NHS Health Research Authority gave ethical approval for this work (REC reference 21/EM/0265). The study protocol (25_005145) was approved by the Research Data Governance process of the Clinical Practice Research Datalink, Medicines and Healthcare products Regulatory Agency.

